# Epigenetic Aging and Biomarkers of Cardiac Stress and Myocardial Injury in US Adults Without Cardiovascular Disease

**DOI:** 10.64898/2026.12.06.26369796

**Authors:** Kyoung-Bok Min, Jin-Young Min

**Author notes:** Correspondence: Jin-Young Min, Institute of Health and Environmental Science, Kongju National University, Gongju-si, Chungcheongnam-do, Republic of Korea.

## Abstract

**Objective:** To examine associations of DNA methylation–based aging measures with cardiac biomarkers and compare standardized association estimates across biomarkers.

**Methods:** This cross-sectional study used 1999-2002 National Health and Nutrition Examination Survey data from US adults aged 50 years or older with available DNA methylation and cardiac biomarker measurements and no self-reported cardiovascular disease. Three prespecified epigenetic aging measures: GrimAge2 acceleration, PhenoAge acceleration, and DunedinPoAm, each expressed per 1-SD higher value. Concentrations of N-terminal pro–B-type natriuretic peptide (NT-proBNP), high-sensitivity cardiac troponin T (hs-cTnT), and high-sensitivity cardiac troponin I (hs-cTnI). Survey-weighted regression accounted for demographic, socioeconomic, and behavioral factors, cardiovascular risk factors, and kidney function. Missing covariates were multiply imputed. False discovery rate (FDR) correction was applied to the 9 primary associations.

**Results:** Among 1954 participants (weighted mean [SD] age, 62.7 [10.0] years; 1005 female [weighted, 56.0%]), each 1-SD higher GrimAge2 acceleration, PhenoAge acceleration, and DunedinPoAm was associated with a 13.9% (95% CI, 6.0%-22.4%), 12.0% (95% CI, 6.0%-18.2%), and 9.5% (95% CI, 3.4%-15.9%) higher NT-proBNP concentration, respectively (all FDR q values <.05). GrimAge2 acceleration was associated with higher hs-cTnT concentrations (4.9%; 95% CI, 0.7%-9.3%) and DunedinPoAm with higher hs-cTnI concentrations (5.1%; 95% CI, 1.2%-9.2%) after FDR correction. None of the 6 between-biomarker contrasts met the FDR threshold. Associations with NT-proBNP persisted across sensitivity analyses.

**Conclusions:** In this cross-sectional study, 3 epigenetic aging measures were consistently associated with higher NT-proBNP concentrations, whereas associations with cardiac troponins were less consistent, and differences in association strength across biomarkers were not established. These findings suggest that interindividual variation in cardiac biomarker concentrations beyond chronological age is associated with differences in systemic epigenetic aging. Longitudinal studies are needed to clarify temporal relationships and assess potential incremental information beyond established cardiovascular risk indicators.

## Introduction

Cardiovascular risk increases with chronological age, yet substantial heterogeneity in cardiovascular health exists among individuals of the same age. DNA methylation–based measures of biological aging offer a complementary approach to characterizing this heterogeneity. Early epigenetic clocks were developed to estimate chronological age,^1,2^ whereas subsequent measures were designed to capture age-related physiological deterioration, mortality risk, or the pace of biological aging, including PhenoAge, GrimAge, GrimAge2, and DunedinPoAm.^3–6^

Accelerated epigenetic aging has been associated with incident cardiovascular disease and cardiovascular mortality in population-based studies,^7–9^ and with disease severity and adverse outcomes in patients with heart failure.^10,11^ However, previous studies have largely focused on clinical cardiovascular outcomes. Investigations of related cardiac phenotypes have included assessments of heart failure stages using a chronological age–trained epigenetic clock^12^ and the development of DNA methylation–based scores for circulating N-terminal pro–B-type natriuretic peptide (NT-proBNP).^13^ Less is known about the associations of established measures of epigenetic aging with circulating biomarkers of cardiac stress and myocardial injury in individuals without clinically recognized cardiovascular disease.

NT-proBNP and high-sensitivity cardiac troponins are biomarkers of hemodynamic cardiac stress and myocardial injury, respectively, and both have prognostic relevance among individuals without known cardiovascular disease.^14,15^ Concentrations of these biomarkers tend to increase with age in adults, even in the absence of clinically recognized cardiovascular disease.^16,17^ Their complementary biological and clinical characteristics provide an opportunity to examine the cardiovascular correlates of biological aging beyond chronological age. Evaluating these biomarkers within the same individuals allows assessment of whether epigenetic aging is associated with biomarkers of cardiac stress, myocardial injury, or both, and whether the magnitudes of these associations differ across biomarkers.

Using data from the National Health and Nutrition Examination Survey (NHANES), 1999-2002, we examined the associations of 3 prespecified measures of epigenetic aging—GrimAge2 acceleration, PhenoAge acceleration, and DunedinPoAm—with NT-proBNP, high-sensitivity cardiac troponin T (hs-cTnT), and high-sensitivity cardiac troponin I (hs-cTnI) among US adults aged 50 years or older without self-reported cardiovascular disease. We evaluated these associations after accounting for conventional cardiovascular risk factors and kidney function and further compared standardized association estimates across biomarkers.

## Methods

### Study Design and Population

This cross-sectional study used data from the National Health and Nutrition Examination Survey (NHANES), 1999-2002, a nationally representative survey of the civilian, noninstitutionalized US population conducted by the National Center for Health Statistics (NCHS). The NCHS Research Ethics Review Board approved the survey protocols (protocol No. 98-12), and participants provided written informed consent.^18^ This study followed the Strengthening the Reporting of Observational Studies in Epidemiology (STROBE) reporting guideline.^19^

Of 21,004 NHANES participants, 4,983 were aged 50 years or older, of whom 2,532 had DNA methylation data and positive DNA methylation subsample weights. Participants with data on all 3 primary epigenetic aging measures and cardiac biomarkers were eligible for inclusion. After exclusion of 64 participants with missing cardiac biomarker data, 2,468 participants remained. Cardiovascular disease was defined as a self-reported physician diagnosis of congestive heart failure, coronary heart disease, angina, myocardial infarction, or stroke. Participants with a history of any of these conditions (n = 484) or unknown cardiovascular disease history (n = 30) were excluded, yielding a final analytic sample of 1,954 participants (eFigure 1 in Supplement 1).

**Figure 1.**
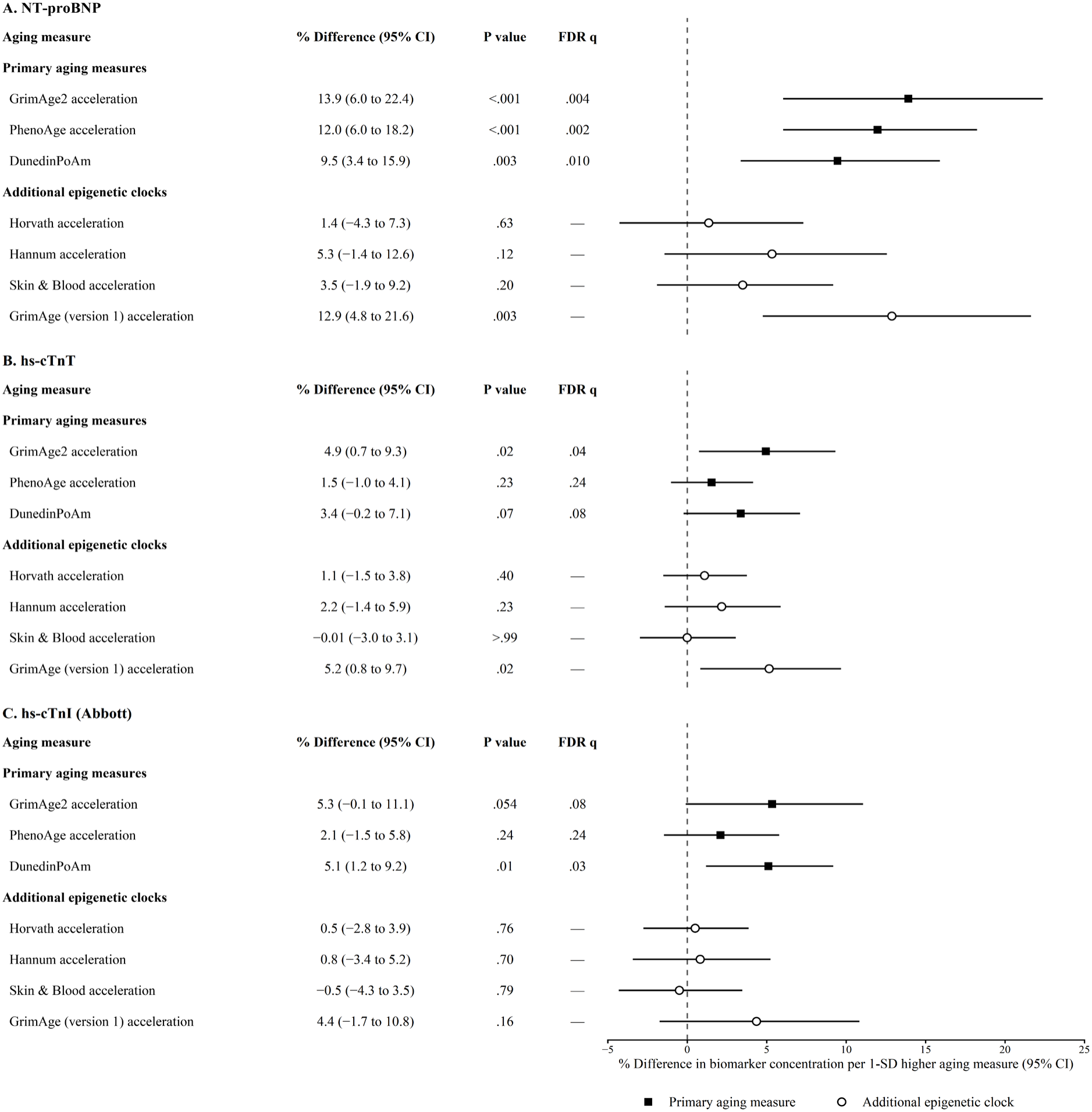
Associations of DNA methylation–based aging measures with cardiac biomarker concentrations Estimates are percentage differences in concentration per 1-SD higher aging measure, with 95% CIs, from regression of natural log–transformed concentrations. Survey-weighted estimates (WTDN4YR) were pooled across 50 imputed data sets using Rubin’s rules with Barnard–Rubin degrees of freedom (complete-data df, 29). All estimates use 1,954 participants. Filled squares denote the 3 primary aging measures; open circles denote additional clocks. FDR q values apply only to the 9 primary Model 3 associations; additional clocks have unadjusted P values. The dashed line indicates no association (0%). All panels share the same scale. Age acceleration was calculated as the weighted age regression residual and standardized in the DNA methylation reference sample (N = 2,532); DunedinPoAm was standardized without age residualization. Model 3 included age, age squared, sex, race and ethnicity, survey cycle, education, family income-to-poverty ratio, smoking status, pack-years, alcohol use, body mass index, leisure-time physical activity, systolic blood pressure, antihypertensive medication use, diabetes, total and HDL cholesterol, and eGFR. Abbreviations: eGFR, estimated glomerular filtration rate; FDR, false discovery rate; HDL, high-density lipoprotein; hs-cTnI, high-sensitivity cardiac troponin I; hs-cTnT, high-sensitivity cardiac troponin T; NT-proBNP, N-terminal pro–B-type natriuretic peptide.

### Epigenetic Aging Measures

DNA methylation was assessed in DNA extracted from blood samples collected during the 1999-2002 survey cycles using the Illumina Infinium MethylationEPIC BeadChip array. Epigenetic aging measures were obtained from the NCHS DNA methylation biomarker data released in July 2024.^20^

The 3 prespecified exposures were GrimAge2 acceleration, PhenoAge acceleration, and DunedinPoAm, representing measures developed to capture mortality-related biological aging, age-related physiological deterioration, and the pace of biological aging, respectively.^3,5,6^ Age acceleration for GrimAge2 and PhenoAge was defined as the residual from a survey-weighted linear regression of estimated epigenetic age on chronological age, fitted in the DNA methylation reference sample (n = 2,532) before application of the remaining eligibility criteria. DunedinPoAm was not residualized for age. All 3 measures were standardized using their respective weighted means and SDs in the reference sample. Standardization parameters were held constant across imputed data sets and regression models, except in the sensitivity analysis addressing age top-coding. Associations are reported per 1-SD higher aging measure.

### Cardiac Biomarkers

The primary outcomes were circulating concentrations of NT-proBNP, hs-cTnT, and hs-cTnI. Biomarkers were measured in stored surplus serum specimens collected during the original NHANES examinations. Laboratory measurements were performed between 2018 and 2020.^21,22^

NT-proBNP and hs-cTnT were measured using the Roche Cobas e601 analyzer, and hs-cTnI was measured using the Abbott ARCHITECT i2000SR analyzer. The respective lower limits of detection (LoDs) were 5 pg/mL, 3 ng/L, and 1.7 ng/L. Measurements of hs-cTnI obtained using the Siemens and Ortho assays were examined in additional analyses.

Biomarker concentrations were natural log–transformed before regression analysis. Positive measured concentrations below the assay-specific LoD were retained, recognizing their greater analytical variability. Substituted values provided in the released NHANES data were retained, and values originally recorded as 0 were replaced with the assay-specific LoD divided by the square root of 2. Alternative handling of concentrations below the LoD was evaluated in sensitivity analyses. Analytical characteristics of the 3 hs-cTnI assays, including the limits of detection and quantitation, are provided in eMethods Table 3, and detailed data-processing procedures are described in the eMethods in Supplement 1.

### Covariates

Covariates were selected a priori on the basis of their relevance to biological aging and cardiovascular health. Demographic characteristics were obtained from the NHANES demographic files. Race and ethnicity were self-reported and classified according to the available NHANES categories as Mexican American, non-Hispanic Black, non-Hispanic White, other Hispanic, and other race, including multiracial participants. Race and ethnicity were included to account for population-level differences in epigenetic aging and cardiovascular health.

Other covariates included age, sex, survey cycle, educational attainment, family income-to-poverty ratio, smoking status, questionnaire-derived smoking pack-years, alcohol use in the previous 12 months, body mass index (BMI), leisure-time physical activity, systolic blood pressure, antihypertensive medication use, diabetes, total cholesterol, high-density lipoprotein cholesterol, and eGFR.

Systolic blood pressure was calculated as the mean of available valid measurements. Diabetes was defined on the basis of self-reported physician diagnosis, use of glucose-lowering medication, or a hemoglobin A1c level of 6.5% or greater. The eGFR was calculated using the 2021 Chronic Kidney Disease Epidemiology Collaboration creatinine equation without a race coefficient^23^ after calibration of serum creatinine measurements from the 1999-2000 survey cycle according to NCHS recommendations.^24^ Detailed covariate definitions, questionnaire-based derivations, and harmonization procedures are provided in the eMethods in Supplement 1.

### Statistical Analysis

Primary analyses accounted for the complex NHANES sampling design using the 4-year DNA methylation subsample weights (WTDN4YR), strata, and primary sampling units, with variance estimation based on Taylor series linearization. Because no joint sampling weight was available for the intersection of the DNA methylation and stored-serum biomarker subsamples, the DNA methylation weights were selected for the primary analysis. All 3 primary cardiac biomarkers were available for 97.5% of the DNA methylation reference sample. The survey design was specified for the reference sample (n = 2,532), and the final analytic sample was analyzed as a domain. Alternative cardiac biomarker subsample weights were evaluated in sensitivity analyses.

Participant characteristics were summarized using unweighted counts and survey-weighted means (SDs), medians (IQRs), or percentages, as appropriate. Descriptive statistics were based on observed data. Correlations among the 3 primary aging measures were estimated using survey-weighted Pearson correlation coefficients.

Missing covariate data were addressed using multiple imputation by chained equations,^25^ with 50 imputed data sets and 30 iterations. The imputation model included the primary exposures, log-transformed outcomes, covariates, survey design information, and an auxiliary family income variable. Exposures, outcomes, eligibility variables, and survey design variables were not imputed. Smoking pack-years were imputed using a constrained predictive mean matching procedure that preserved structural zero values among never smokers and restricted eligible donors according to recipient-specific ranges derived from available smoking questionnaire responses. The imputation procedure was revised after initial quality assessment identified inconsistencies between imputed pack-years and individual questionnaire responses. The rationale for this revision, imputation specifications, and diagnostic results are documented in the eMethods in Supplement 1.

Each log-transformed cardiac biomarker was regressed separately on each standardized aging measure using survey-weighted linear regression. Model 1 adjusted for age, a centered quadratic age term, sex, race and ethnicity, and survey cycle. Model 2 additionally adjusted for educational attainment, family income-to-poverty ratio, smoking status, pack-years, alcohol use, BMI, and leisure-time physical activity. Model 3, the prespecified primary model, additionally adjusted for systolic blood pressure, antihypertensive medication use, diabetes, total and high-density lipoprotein cholesterol, and eGFR. Regression coefficients and 95% CIs were back-transformed as 100 × [exp(β) − 1] and expressed as percentage differences in biomarker concentration per 1-SD higher aging measure.

Estimates were pooled across the 50 imputed data sets using Rubin’s rules with the Barnard-Rubin small-sample degrees-of-freedom adjustment.^26^ The survey design comprised 57 primary sampling units and 28 strata, yielding 29 design degrees of freedom. These were specified a priori as the complete-data degrees of freedom for pooled inference. The sensitivity of statistical inference to this choice was evaluated using the default survey residual degrees of freedom. The Benjamini-Hochberg procedure^27^ was used to control the false discovery rate (FDR) across the 9 primary associations in model 3 (3 aging measures × 3 biomarkers). An FDR q value of less than .05 was considered statistically significant.

To compare association estimates across biomarkers, each log-transformed biomarker was standardized using its weighted mean and SD in the final analytic sample. Within-person differences between standardized NT-proBNP and each standardized troponin concentration were regressed on each primary aging measure using model 3 covariates. This approach accounted for the covariance between biomarker-specific regression estimates. The 6 contrasts were evaluated as a separate FDR testing family. Although between-biomarker comparisons were included in the initial analysis plan, the final contrast specifications and multiplicity adjustment were determined after examination of the primary associations but before estimation of the contrasts.

Additional analyses examined 4 other epigenetic clocks (Horvath, Hannum, Skin and Blood, and GrimAge [version 1]) using age-residualized, standardized measures in model 3. Associations with hs-cTnI measured using the Siemens and Ortho assays were evaluated in participants with available measurements for the corresponding assay. A post hoc exploratory analysis of age-residualized, standardized DNA methylation–estimated telomere length was added after examination of the other results.

Sensitivity analyses included additional adjustment for estimated leukocyte composition, C-reactive protein (CRP), or lipid-lowering medication use; restriction to participants with an eGFR of 60 mL/min/1.73 m^2^ or greater or to never smokers; omission of smoking pack-years; complete-case analysis; alternative survey weighting; unweighted regression; replacement of below-LoD concentrations with LoD divided by the square root of 2; left-censored regression; use of the default survey residual degrees of freedom; and exclusion of participants with top-coded age (≥85 years), with restandardization in the restricted reference sample. These analyses and the additional aging measure and assay analyses were evaluated using effect estimates and 95% CIs without further multiplicity adjustment.

All statistical tests were 2-sided. Analyses were performed in December 2026 using R, version 4.6.1.

## Results

### Study Population

Table 1 presents the characteristics of the 1954 participants based on observed data before multiple imputation. The weighted mean (SD) age was 62.7 (10.0) years, 1005 participants (weighted, 56.0%) were female, and 756 (weighted, 77.2%) were non-Hispanic White. The weighted prevalence of current smoking, antihypertensive medication use, and diabetes was 17.2%, 31.2%, and 12.7%, respectively. The weighted mean (SD) eGFR was 83.6 (17.0) mL/min/1.73 m^2^.

**Table 1.**
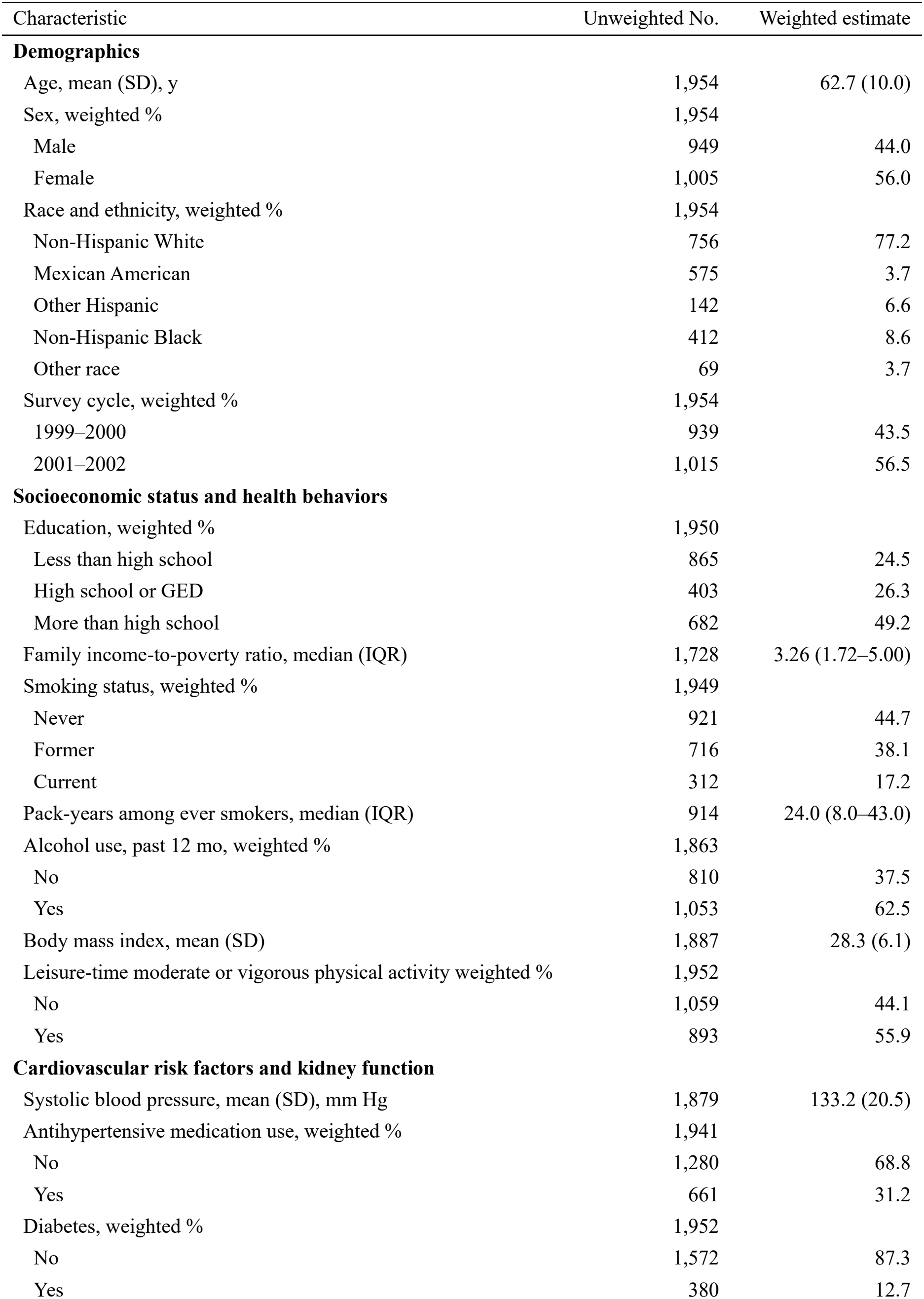
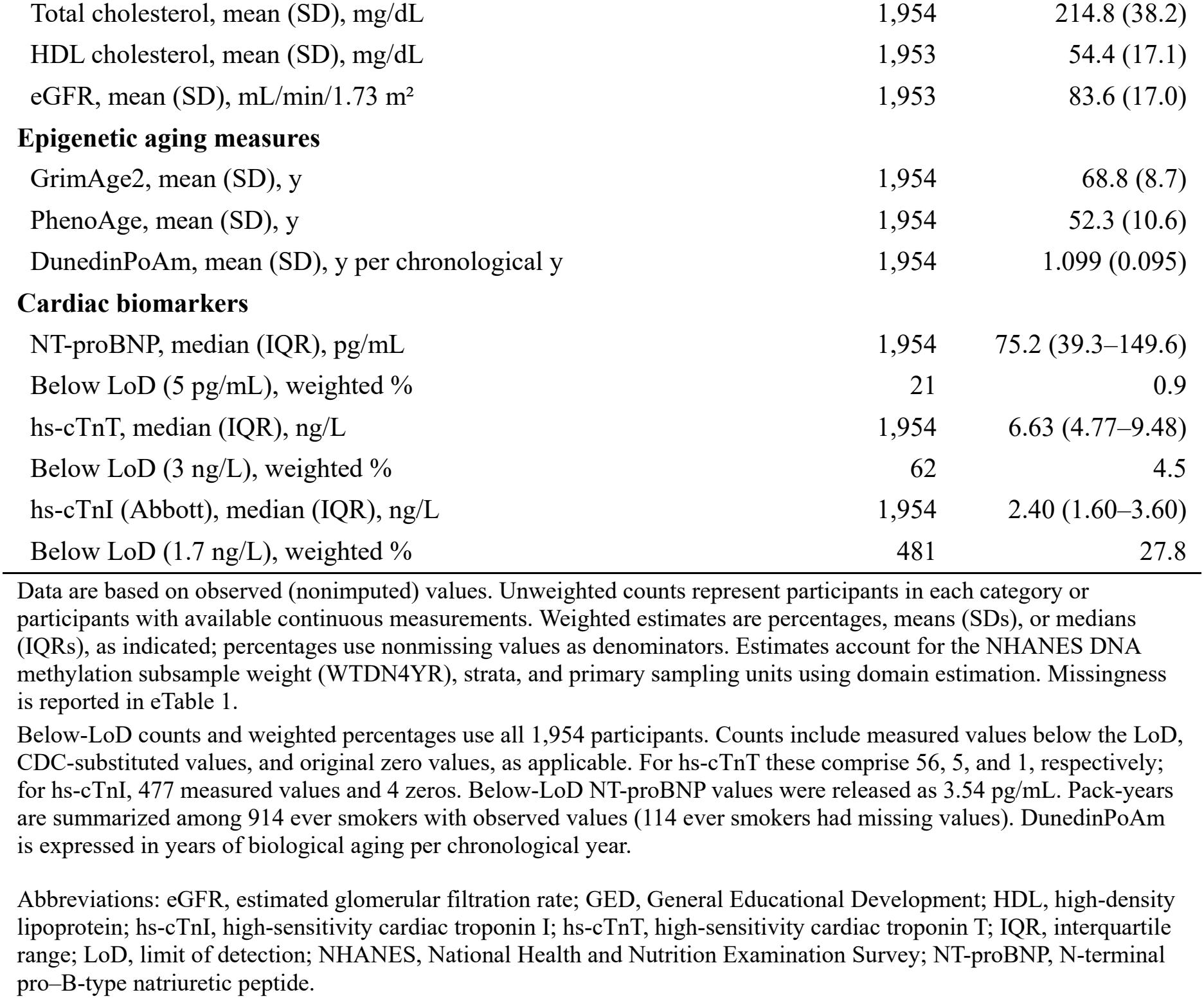
Characteristics of the study population (N = 1,954)

The weighted mean (SD) values of GrimAge2 and PhenoAge were 68.8 (8.7) years and 52.3 (10.6) years, respectively, and that of DunedinPoAm was 1.099 (0.095). The weighted median concentrations of NT-proBNP, hs-cTnT, and hs-cTnI (Abbott) were 75.2 pg/mL (IQR, 39.3-149.6 pg/mL), 6.63 ng/L (IQR, 4.77-9.48 ng/L), and 2.40 ng/L (IQR, 1.60-3.60 ng/L), respectively. The weighted proportions of values classified as below the respective limits of detection were 0.9%, 4.5%, and 27.8%.

Missing data and correlations among the primary aging measures are summarized in eTable 1 in Supplement 1. No primary exposure or outcome data were missing, and complete data for all model 3 covariates were available for 1486 participants (76.0%). Missingness was greatest for the family income-to-poverty ratio (11.6%) and smoking pack-years (6.1%). Survey-weighted Pearson correlation coefficients were 0.45 between GrimAge2 acceleration and PhenoAge acceleration, 0.77 between GrimAge2 acceleration and DunedinPoAm, and 0.36 between PhenoAge acceleration and DunedinPoAm.

### Associations of Epigenetic Aging Measures With Cardiac Biomarkers

Figure 1 shows the fully adjusted associations of the 7 epigenetic aging measures with the 3 cardiac biomarkers. All 3 primary aging measures were associated with higher NT-proBNP concentrations (Figure 1A). Each 1-SD higher value of GrimAge2 acceleration, PhenoAge acceleration, and DunedinPoAm was associated with a 13.9% (95% CI, 6.0%-22.4%; q = .004), 12.0% (95% CI, 6.0%-18.2%; q = .002), and 9.5% (95% CI, 3.4%-15.9%; q = .010) higher NT-proBNP concentration, respectively. Associations with cardiac troponins were less consistent (Figure 1B and C). GrimAge2 acceleration was associated with higher hs-cTnT concentrations (4.9%; 95% CI, 0.7%-9.3%; q = .04), and DunedinPoAm was associated with higher hs-cTnI (Abbott) concentrations (5.1%; 95% CI, 1.2%-9.2%; q = .03). The remaining 4 troponin associations did not meet the FDR threshold. Overall, 5 of the 9 primary associations met this threshold.

Among the additional epigenetic clocks shown in Figure 1, GrimAge (version 1) acceleration was associated with higher NT-proBNP (12.9%; 95% CI, 4.8%-21.6%) and hs-cTnT (5.2%; 95% CI, 0.8%-9.7%) concentrations. For Horvath, Hannum, and Skin and Blood age acceleration, the 95% CIs included the null for all 3 biomarkers. Analyses of the additional clocks were not adjusted for multiple comparisons.

eTable 2 in Supplement 1 presents estimates from the 3 sequential adjustment models for the primary aging measures and fully adjusted estimates for the additional aging measures. For NT-proBNP, the 95% CIs for all 3 associations excluded the null in each adjustment model, although estimates for PhenoAge acceleration and DunedinPoAm were smaller in model 3 than in model 1. For cardiac troponins, all 6 associations had 95% CIs excluding the null in model 1, and all 6 point estimates were smaller in model 3 than in model 1. In a post hoc exploratory analysis, each 1-SD higher age-adjusted DNA methylation–estimated telomere length was associated with lower NT-proBNP (−5.3%; 95% CI, −9.9% to −0.4%) and hs-cTnI (Abbott) (−5.0%; 95% CI, −8.1% to −1.7%) concentrations, whereas the 95% CI for hs-cTnT included the null. This exploratory analysis was not adjusted for multiple comparisons.

### Comparisons of Associations Across Cardiac Biomarkers

Table 2 presents contrasts in standardized association estimates between NT-proBNP and each cardiac troponin. All 6 contrasts were positive, indicating numerically larger estimates for NT-proBNP than for the respective troponins. Differences in standardized regression coefficients ranged from 0.014 to 0.073, with none meeting the FDR threshold (q values, .061-.688).

**Table 2.**
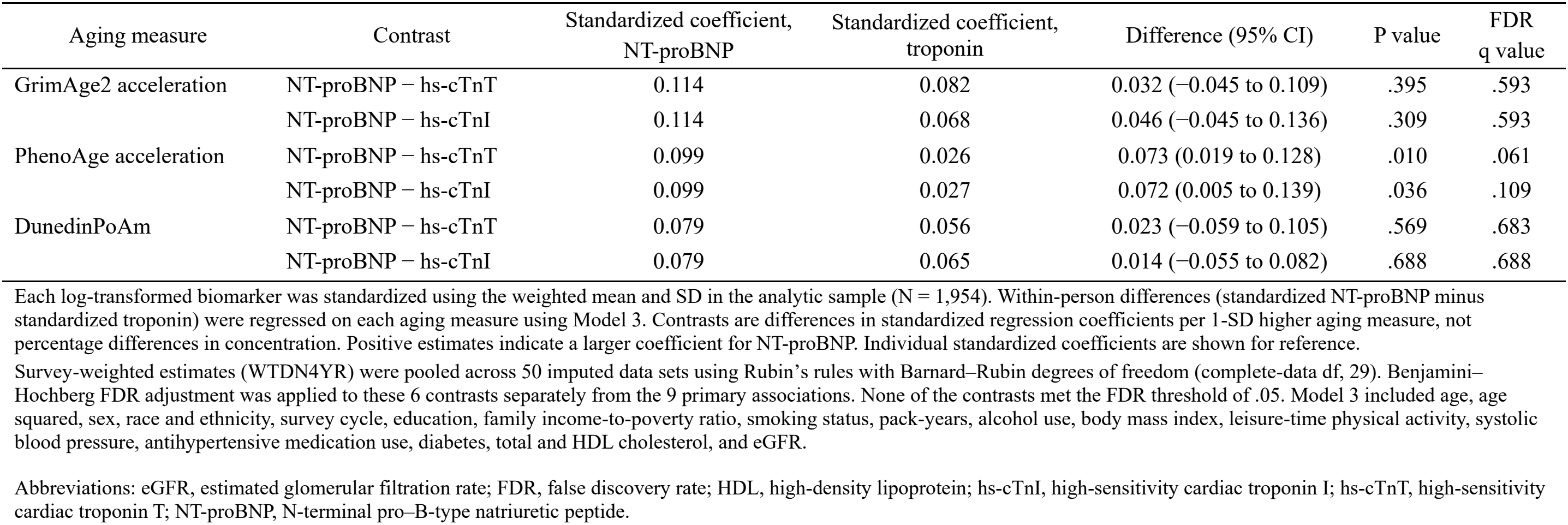
Contrasts in standardized associations of epigenetic aging with cardiac biomarkers.

| Aging measure | Contrast | Standardized coefficient,<br>NT-proBNP | Standardized coefficient, troponin | Difference (95% CI) | P value | FDR<br>q value |
|---|---|---|---|---|---|---|
| GrimAge2 acceleration | NT-proBNP − hs-cTnT | 0.114 | 0.082 | 0.032 (−0.045 to 0.109) | .395 | .593 |
|  | NT-proBNP − hs-cTnI | 0.114 | 0.068 | 0.046 (−0.045 to 0.136) | .309 | .593 |
| PhenoAge acceleration | NT-proBNP − hs-cTnT | 0.099 | 0.026 | 0.073 (0.019 to 0.128) | .010 | .061 |
|  | NT-proBNP − hs-cTnI | 0.099 | 0.027 | 0.072 (0.005 to 0.139) | .036 | .109 |
| DunedinPoAm | NT-proBNP − hs-cTnT | 0.079 | 0.056 | 0.023 (−0.059 to 0.105) | .569 | .683 |
|  | NT-proBNP − hs-cTnI | 0.079 | 0.065 | 0.014 (−0.055 to 0.082) | .688 | .688 |

Each log-transformed biomarker was standardized using the weighted mean and SD in the analytic sample (N = 1,954). Within-person differences (standardized NT-proBNP minus standardized troponin) were regressed on each aging measure using Model 3. Contrasts are differences in standardized regression coefficients per 1-SD higher aging measure, not percentage differences in concentration. Positive estimates indicate a larger coefficient for NT-proBNP. Individual standardized coefficients are shown for reference.
Survey-weighted estimates (WTDN4YR) were pooled across 50 imputed data sets using Rubin’s rules with Barnard–Rubin degrees of freedom (complete-data df, 29). Benjamini–Hochberg FDR adjustment was applied to these 6 contrasts separately from the 9 primary associations. None of the contrasts met the FDR threshold of .05. Model 3 included age, age squared, sex, race and ethnicity, survey cycle, education, family income-to-poverty ratio, smoking status, pack-years, alcohol use, body mass index, leisure-time physical activity, systolic blood pressure, antihypertensive medication use, diabetes, total and HDL cholesterol, and eGFR.
Abbreviations: eGFR, estimated glomerular filtration rate; FDR, false discovery rate; HDL, high-density lipoprotein; hs-cTnI, high-sensitivity cardiac troponin I; hs-cTnT, high-sensitivity cardiac troponin T; NT-proBNP, N-terminal pro–B-type natriuretic peptide.

### Associations Across hs-cTnI Assays

Figure 2 shows the associations of the 3 primary aging measures with hs-cTnI concentrations across the Abbott (n = 1954), Siemens (n = 1908), and Ortho (n = 1945) assays. Association estimates varied across assays. Estimates for the Siemens assay were close to the null (range, −0.4% to 2.6%), with wide 95% CIs that included the null. For the Ortho assay, positive associations with 95% CIs excluding the null were observed for PhenoAge acceleration (7.5%; 95% CI, 0.5%-15.0%) and DunedinPoAm (11.7%; 95% CI, 2.6%-21.5%). Analyses of the alternative assays were not adjusted for multiple comparisons.

**Figure 2.**
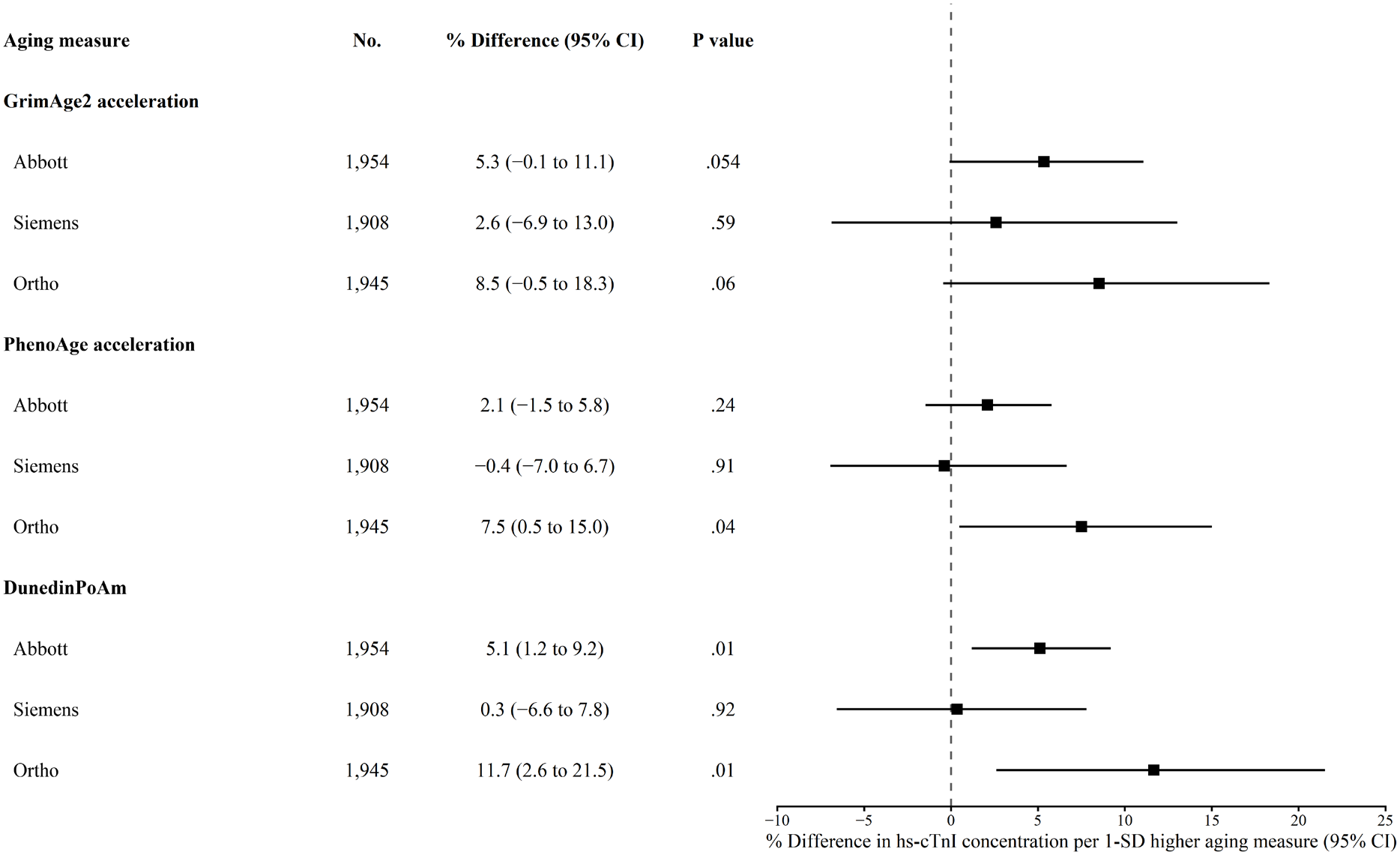
Associations of primary epigenetic aging measures with high-sensitivity cardiac troponin I across 3 assays Estimates are percentage differences in concentration per 1-SD higher aging measure, with 95% CIs, from regression of natural log–transformed concentrations. Survey-weighted estimates (WTDN4YR) were pooled across 50 imputed data sets using Rubin’s rules with Barnard–Rubin degrees of freedom (complete-data df, 29). Abbott was the primary hs-cTnI assay (N = 1,954); Siemens and Ortho were supplementary domain analyses (N = 1,908 and 1,945, respectively). P values are unadjusted; no FDR adjustment was applied to the supplementary assays. The dashed line indicates no association (0%). Model 3 included age, age squared, sex, race and ethnicity, survey cycle, education, family income-to-poverty ratio, smoking status, pack-years, alcohol use, body mass index, leisure-time physical activity, systolic blood pressure, antihypertensive medication use, diabetes, total and HDL cholesterol, and eGFR. Weighted percentages below the assay limit of quantitation were 45.4% for Abbott, 31.3% for Siemens, and 66.3% for Ortho. Positive measured concentrations below the limit of detection were retained, CDC-substituted values were retained, and original zeros were replaced with LoD/√2 before log transformation. Detailed assay characteristics are provided in eMethods Table 3 in Supplement 1. No formal between-assay contrasts were performed. Abbreviations: eGFR, estimated glomerular filtration rate; FDR, false discovery rate; HDL, high-density lipoprotein; hs-cTnI, high-sensitivity cardiac troponin I; LoD, limit of detection.

The analytical characteristics of the 3 hs-cTnI assays are summarized in eMethods Table 3 in Supplement 1. The weighted proportions of values classified as below the assay-specific limits of detection were 27.8% for Abbott, 15.2% for Siemens, and 27.2% for Ortho. The corresponding proportions below the limits of quantitation were 45.4%, 31.3%, and 66.3%, respectively.

### Sensitivity Analyses

Figure 3 shows the associations of the 3 primary aging measures with NT-proBNP in selected sensitivity analyses. The 95% CIs for all 3 associations continued to exclude the null after additional adjustment for estimated leukocyte composition or CRP, restriction to participants with an eGFR of 60 mL/min/1.73 m^2^ or greater, and restriction to never smokers. After additional adjustment for CRP, the estimates for GrimAge2 acceleration, PhenoAge acceleration, and DunedinPoAm decreased to 10.1% (95% CI, 1.5%-19.5%), 10.3% (95% CI, 4.8%-16.1%), and 6.2% (95% CI, 0.8%-11.8%), respectively. Among never smokers, each 1-SD higher GrimAge2 acceleration was associated with a 22.1% (95% CI, 11.8%-33.3%) higher NT-proBNP concentration.

**Figure 3.**
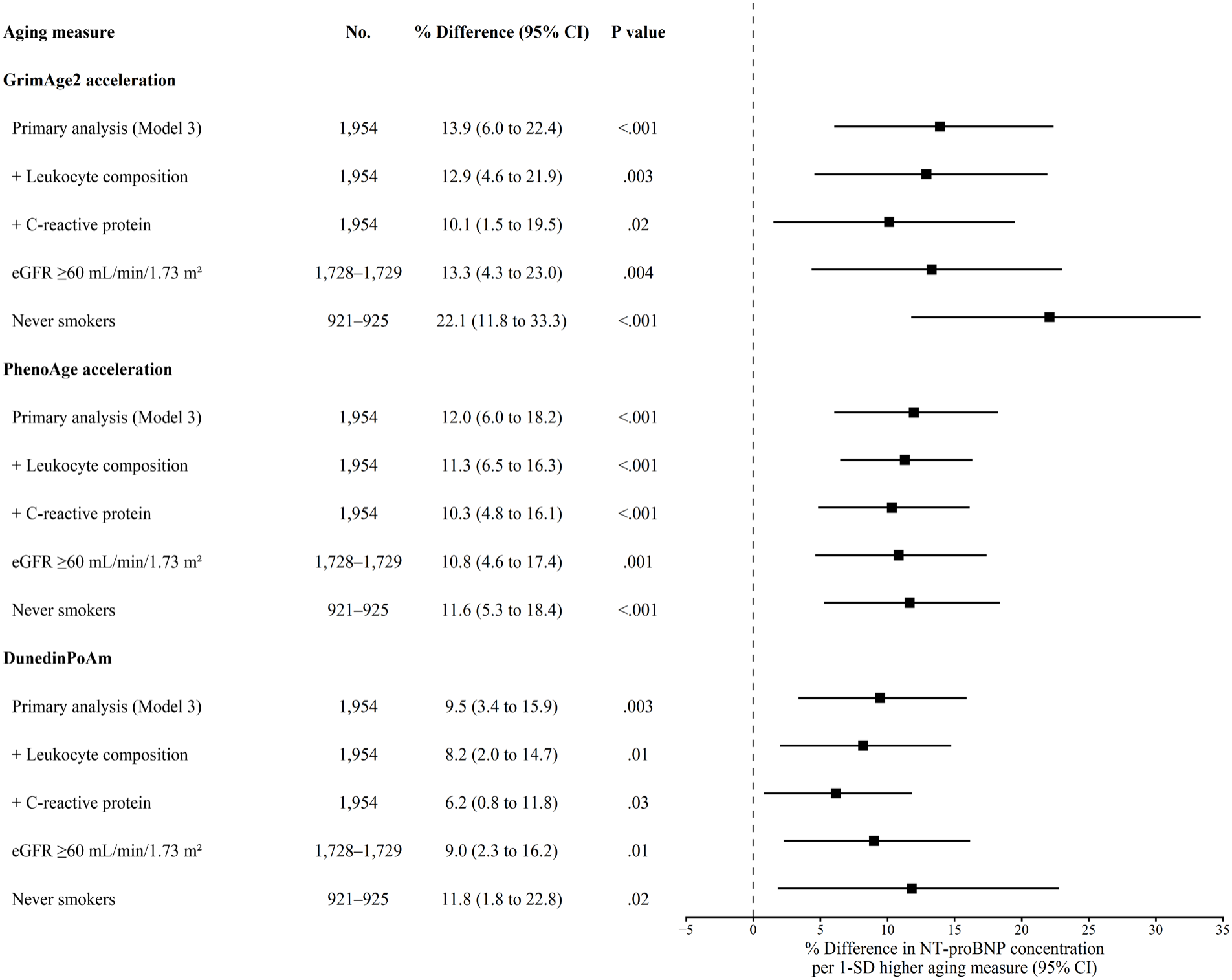
Associations of primary epigenetic aging measures with NT-proBNP in selected sensitivity analyses Estimates are percentage differences in concentration per 1-SD higher aging measure, with 95% CIs, from regression of natural log–transformed concentrations. Survey-weighted estimates (WTDN4YR) were pooled across 50 imputed data sets using Rubin’s rules with Barnard–Rubin degrees of freedom (complete-data df, 29). The primary Model 3 estimates are shown alongside 4 sensitivity analyses: additional adjustment for estimated leukocyte composition or log-transformed C-reactive protein, restriction to eGFR ≥60 mL/min/1.73 m^2^, and restriction to never smokers. Smoking status and pack-years were omitted from models restricted to never smokers. Sample-size ranges reflect variation across imputations. Sensitivity P values were not adjusted for multiple comparisons. The dashed line indicates no association (0%). Full results for all 3 biomarkers are in eTables 3 and 4. Abbreviations: CRP, C-reactive protein; eGFR, estimated glomerular filtration rate; NT-proBNP, N-terminal pro–B-type natriuretic peptide.

Results for all 3 cardiac biomarkers are presented in eTable 3 in Supplement 1. After additional adjustment for estimated leukocyte composition, the 95% CIs included the null for all 6 troponin associations. Restriction to participants with an eGFR of 60 mL/min/1.73 m^2^ or greater yielded estimates similar to those of the primary analysis. Among never smokers, each 1-SD higher value of GrimAge2 acceleration and DunedinPoAm was associated with a 14.7% (95% CI, 6.4%-23.6%) and 8.2% (95% CI, 1.1%-15.9%) higher hs-cTnI (Abbott) concentration, respectively.

eTable 4 in Supplement 1 presents results across alternative analytical specifications. The 95% CIs for all 3 NT-proBNP associations excluded the null across these specifications, with point estimates ranging from 9.0% to 18.7%. Estimates from complete-case analysis, alternative survey weighting, omission of pack-years, substitution of values below the limits of detection, and left-censored (Tobit) regression were generally similar to those of the primary analysis. Results for cardiac troponins varied by specification: all 6 associations had 95% CIs excluding the null in unweighted analyses, whereas none did when the default survey residual degrees of freedom were used. Sensitivity analyses were not adjusted for multiple comparisons.

## Discussion

In this cross-sectional study of US adults aged 50 years or older without self-reported cardiovascular disease, all 3 prespecified measures of epigenetic aging were associated with higher NT-proBNP concentrations after accounting for chronological age, conventional cardiovascular risk factors, and kidney function. NT-proBNP concentrations were approximately 9% to 14% higher per 1-SD higher aging measure, whereas associations with cardiac troponins were less consistent. The NT-proBNP associations persisted across sensitivity analyses, although estimates were attenuated after additional adjustment for CRP. Direct comparisons of standardized association estimates did not establish differences between biomarkers after correction for multiple comparisons. These findings extend the evidence linking epigenetic aging to cardiovascular health by characterizing its associations with circulating cardiac biomarkers in individuals without clinically recognized cardiovascular disease.

Cardiovascular aging encompasses structural, functional, and molecular changes that are incompletely captured by chronological age.^28^ Recent frameworks for assessing cardiac aging include NT-proBNP and hs-cTnT among candidate circulating biomarkers, while emphasizing the need for further validation.^29^ Proteomic studies have also demonstrated substantial variation in aging across organs within individuals.^30^ Although previous studies have linked epigenetic aging to clinical cardiovascular outcomes,^7–11^ less is known about its relationship with circulating markers of cardiac physiology. The present findings suggest that systemic epigenetic aging is associated with variation in these markers beyond chronological age. However, blood-based epigenetic aging measures should not be interpreted as direct measures of myocardial aging.

NT-proBNP has previously been proposed as a candidate marker of biological age on the basis of its associations with chronological age and mortality in older adults.^31^ Our findings complement this work by demonstrating associations with molecular measures of aging developed using different training targets. Interpretation requires consideration of noncardiac determinants of NT-proBNP, including kidney function and body composition.^32,33^ In a previous NHANES analysis of adults without cardiovascular disease, greater lean mass was associated with lower NT-proBNP concentrations independently of adiposity.^32^ Adjustment for BMI may therefore incompletely account for body composition. The persistence of the associations after adjustment for eGFR and restriction to participants with preserved kidney function suggests that measured kidney function alone is unlikely to explain the findings. Nevertheless, residual variation in kidney function, body composition, and unrecognized cardiac dysfunction may contribute to these associations, which may reflect overlapping cardiac and systemic physiological processes.

The associations across cardiac biomarkers warrant consideration of their biological and analytical characteristics. In the Atherosclerosis Risk in Communities (ARIC) Study, higher NT-proBNP and hs-cTnI concentrations, but not hs-cTnT concentrations, were associated with subsequent declines in left ventricular function over approximately 7 years in older adults without overt cardiovascular disease.^34^ Differences in the genetic determinants and clinical correlates of cardiac troponins T and I have also been reported.^35^ Although these observations support the complementary nature of cardiac biomarkers, none of the 6 between-biomarker contrasts in our study remained statistically significant after FDR correction. The more consistent associations with NT-proBNP therefore do not establish a preferential relationship of epigenetic aging with cardiac stress rather than myocardial injury.

Analytical characteristics may also contribute to uncertainty in the troponin estimates. In a previous NHANES investigation, correlations among the same 4 high-sensitivity troponin assays ranged from 0.53 to 0.77, although all assays were associated with mortality after multivariable adjustment.^15^ In the present study, association estimates varied across hs-cTnI assays, and substantial proportions of concentrations were below assay-specific limits of quantitation, particularly for the Ortho assay (weighted, 66.3%). Although alternative handling of concentrations below the limits of detection yielded estimates similar to those of the primary analysis, reduced analytical precision at low concentrations remains relevant to interpretation. Differences in assay characteristics and sample composition may contribute to the observed variation; however, assay-specific differences in association strength were not formally tested.

The findings should also be interpreted in light of the information incorporated into epigenetic aging algorithms. GrimAge2 includes DNA methylation–based surrogates of circulating biomarkers, such as cystatin C, growth differentiation factor 15, adrenomedullin, CRP, and hemoglobin A1c, as well as a methylation-based estimate of smoking exposure.^4,5^ Previous research in the Coronary Artery Risk Development in Young Adults (CARDIA) and Framingham studies has linked epigenetic age acceleration, particularly GrimAge acceleration, to long-term cardiovascular health.^36^ Associations with cardiac biomarkers may therefore partly reflect cardiovascular risk-related information embedded in these algorithms. The persistence of the GrimAge2 association with NT-proBNP among never smokers suggests that self-reported smoking history alone is unlikely to account for the findings. Associations with PhenoAge acceleration and DunedinPoAm, which have different training objectives,^3,6^ further indicate that the findings were not confined to a single algorithm.

In contrast, no clear associations were observed for clocks trained primarily to estimate chronological age. Differences across clocks have also been reported in patients with established heart failure.^10^ However, chronological age–trained clocks have been associated with incident cardiovascular outcomes in ARIC^37^ and with cardiometabolic and other physiological characteristics in the Project Baseline Health Study.^38^ Differences in populations, cardiovascular phenotypes, and analytical approaches may partly explain these observations. Thus, our findings do not establish the superiority of any aging measure or exclude the cardiovascular relevance of chronological age–trained clocks. Rather, they highlight the importance of considering the phenotype under investigation when selecting and interpreting measures of biological aging.

Additional adjustment for CRP attenuated the associations with NT-proBNP, particularly for GrimAge2 acceleration and DunedinPoAm. Chronic low-grade inflammation is a feature of aging implicated in cardiovascular disease and functional deterioration.^39^ A previous analysis of the same NHANES survey cycles reported associations of circulating CRP with Hannum and PhenoAge acceleration.^40^ Our findings are compatible with shared inflammation-related variation between epigenetic aging and NT-proBNP concentrations. Interpretation of the GrimAge2 association is complicated by the inclusion of a methylation-based surrogate of CRP in the algorithm.^5^ The attenuation observed for DunedinPoAm suggests that this pattern may not be confined to that feature of GrimAge2. However, covariate adjustment in a cross-sectional study cannot distinguish confounding from mediation or other shared biological processes, and the overlapping NHANES source populations preclude interpreting the previous study as independent replication.

These findings have implications for research on cardiovascular aging but do not establish clinical utility. Associations with established prognostic biomarkers do not demonstrate that epigenetic aging measures improve cardiovascular risk prediction.^41^ In CARDIA, clinical biomarker–based measures of accelerated aging and conventional cardiovascular risk scores were more strongly associated with incident cardiovascular disease than the epigenetic aging measures examined.^42^ Longitudinal studies incorporating repeated measurements of epigenetic aging and cardiac biomarkers, cardiac imaging, and clinical outcomes are needed to determine whether molecular aging measures provide information beyond established cardiovascular risk indicators. The prognostic relevance of longitudinal changes in cardiac troponin concentrations further supports the importance of repeated biomarker assessment.^43^

This study has several limitations. First, the cross-sectional design precludes determination of temporality and causality. Cardiovascular disease status was based on self-reported physician diagnoses, and unrecognized cardiovascular disease may have been present. Second, cardiac biomarkers were measured in long-term stored serum specimens, and a substantial proportion of hs-cTnI concentrations were below the assay-specific limits of quantitation. Third, residual confounding remains possible, particularly from aspects of body composition, kidney function, and smoking exposure not fully captured by available covariates. Multiple imputation relied on assumptions regarding the missing data mechanism, and uncertainty remained in the estimation of cumulative smoking exposure. Age top-coding may also have resulted in incomplete adjustment among the oldest participants. Fourth, the intersection of 2 NHANES subsamples may introduce selection not fully accounted for by the DNA methylation subsample weights. Some association estimates were larger in unweighted analyses, and inference for troponin associations was sensitive to the choice of degrees of freedom. Fifth, the final specifications for between-biomarker contrasts were determined after the primary results were known, although before estimation of the contrasts. Additional aging measure and assay analyses were not adjusted for multiple comparisons, and the post hoc analysis of DNA methylation–estimated telomere length was exploratory. Finally, cardiac imaging and incident cardiovascular outcomes were not examined. The use of data from adults aged 50 years or older in NHANES 1999-2002 may also limit generalizability to younger adults and contemporary populations.

## Conclusions

In this cross-sectional study of US adults aged 50 years or older without self-reported cardiovascular disease, 3 prespecified measures of epigenetic aging were consistently associated with higher NT-proBNP concentrations after adjustment for chronological age, cardiovascular risk factors, and kidney function, whereas associations with cardiac troponins were less consistent, and differences in association strength across biomarkers were not established. These findings suggest that interindividual variation in cardiac biomarker concentrations beyond chronological age is associated with differences in systemic epigenetic aging. Longitudinal studies are needed to clarify temporal relationships and determine whether epigenetic aging measures provide information beyond established cardiovascular risk indicators.

## Data Availability

All data used in this study are publicly available from the National Health and Nutrition Examination Survey (NHANES), conducted by the National Center for Health Statistics, Centers for Disease Control and Prevention.
NHANES survey data:
https://wwwn.cdc.gov/nchs/nhanes/
DNA methylation-based aging measures:
https://wwwn.cdc.gov/nchs/nhanes/dnam/
NT-proBNP:
https://wwwn.cdc.gov/Nchs/Data/Nhanes/Public/1999/DataFiles/SSBNP_A.htm
High-sensitivity cardiac troponins:
https://wwwn.cdc.gov/Nchs/Data/Nhanes/Public/1999/DataFiles/SSTROP_A.htm

