## Supplementary Methods, Tables, and Figure for "Epigenetic Aging and Biomarkers of Cardiac Stress and Myocardial Injury in US Adults Without Cardiovascular Disease"

### Supplementary materials

#### I. eMethods


1. Epigenetic aging measures
2. Cardiac biomarkers and handling of low concentrations
3. Covariates
4. Survey design and multiple imputation
5. Additional and sensitivity analyses


#### II. eMethods Tables


Table 1. Variable definitions and derivation

Table 2. Multiple imputation methods and diagnostics

Table 3. Analytical characteristics of the 3 high-sensitivity cardiac Troponin I assays


#### III. eTables and eFigure


eTable 1. Missing data and correlations among primary epigenetic aging measures

eTable 2. Primary and secondary associations of epigenetic aging measures with cardiac biomarkers

eTable 3. Sensitivity analyses for biological and clinical factors

eTable 4. Robustness across alternative analytical specifications

eFigure 1. Flow of participants through the study

### I. eMethods

#### 1. Epigenetic Aging Measures

The DNA methylation reference sample comprised 2,532 participants aged 50 years or older with positive 4-year DNA methylation subsample weights (WTDN4YR). For GrimAge2 and PhenoAge, age acceleration was calculated as the residual from a weighted linear regression of the respective DNA methylation age estimate on chronological age. Residuals were standardized using their weighted means and SDs in the reference sample. DunedinPoAm was standardized directly without age residualization. All standardization parameters were fixed before restriction to the final analytic sample and were held constant across regression models and imputed data sets.

Additional epigenetic clocks (Horvath, Hannum, Skin and Blood, and GrimAge [version 1]) and DNA methylation–estimated telomere length (DNAmTL) were age-residualized and standardized using the same reference-sample approach. The original direction of DNAmTL was retained, with higher values indicating longer estimated telomere length relative to chronological age.

Chronological age was top-coded at 85 years in the public-use NHANES data. Participants with top-coded age were retained in the primary analysis. In a sensitivity analysis excluding these participants, age residuals and standardization parameters were recalculated in the reference sample restricted to ages 50 to 84 years.

#### 2. Cardiac Biomarkers and Handling of Low Concentrations

The lower limits of detection (LoDs) were 5 pg/mL for NT-proBNP, 3 ng/L for Roche hs-cTnT, and 1.7 ng/L for Abbott hs-cTnI. Positive measured concentrations below the LoD were retained in the primary analysis. Substituted values provided by the National Center for Health Statistics were retained, including values assigned to NT-proBNP concentrations outside the reportable range. Troponin concentrations originally recorded as 0 were replaced with the assay-specific LoD divided by the square root of 2 before natural log transformation. This replacement was an investigator-defined analytical rule. The same processing rules were applied to the alternative hs-cTnI assays (Siemens and Ortho), with LoDs of 1.6 and 0.39 ng/L, respectively. Analyses were restricted to participants with available measurements for each assay.

Counts below the LoD and limit of quantitation (LoQ) were determined using the released concentrations and relevant assay-specific comment codes before investigator-defined replacement of zero values. Values equal to the corresponding threshold were not classified as below that threshold. Original zero values, CDC-substituted values, and positive measured concentrations were distinguished without double counting. Assay-specific characteristics and weighted and unweighted proportions below the LoD and LoQ are reported in eMethods Table 3.

#### 3. Covariates

Variable definitions and derivation procedures are provided in eMethods Table 1. Covariates were harmonized across the 2 NHANES survey cycles using the corresponding questionnaire and laboratory documentation.

Smoking pack-years were calculated from reported smoking duration and intensity, with separate calculations for former, current daily, and current nondaily smokers. Never smokers were assigned structural zero values. Pack-years were considered missing when required questionnaire information was unavailable, participants reported never having smoked regularly, or the calculated duration was negative. Diabetes was defined using self-reported physician diagnosis, glucose-lowering medication use, and glycated hemoglobin. In the 1999-2000 cycle, missing insulin-use responses among participants reporting no diabetes diagnosis or borderline diabetes were classified as nonuse of insulin, reflecting the questionnaire skip pattern. Refused and unknown responses were not reclassified as nonuse. Serum creatinine concentrations from 1999-2000 were calibrated using the equation: adjusted creatinine = 1.013 × original creatinine + 0.147 mg/dL. Released creatinine values from 2001-2002 were used without additional calibration. Estimated glomerular filtration rate (eGFR) was calculated using the 2021 CKD-EPI creatinine equation without a race coefficient.

#### 4. Survey Design and Multiple Imputation

The survey design was constructed in the DNA methylation reference sample using WTDN4YR, masked strata, and primary sampling units, with primary sampling units nested within strata. The analytic sample was specified as a survey domain. The 4-year weights were used without rescaling. The design comprised 57 primary sampling units and 28 strata, yielding 29 design degrees of freedom.

Multiple imputation by chained equations was performed in the analytic sample ($N = 1,954$), using 50 imputed data sets, 30 iterations, and a fixed random seed. Predictors included the 3 primary aging measures, 3 log-transformed cardiac biomarkers, model covariates, log-transformed sampling weights, strata, primary sampling units, and an auxiliary family income variable. Survey cycle was excluded from the imputation predictor set because of collinearity with strata. The quadratic age term was derived deterministically and was not imputed separately. Predictive mean matching with 5 donors was used for continuous covariates. Binary, nominal, and ordinal variables were imputed using logistic, multinomial, and proportional-odds regression, respectively. Variable-specific methods and diagnostics are summarized in eMethods Table 2.

For smoking pack-years, structural zero values were preserved for never smokers. Among ever smokers, predictive mean matching was restricted to observed donors whose pack-years were compatible with recipient-specific ranges derived from available smoking questionnaire responses. These ranges incorporated reported smoking intensity and duration, allowed for rounding of reported ages, and accommodated top-coded values. Restrictions were applied during donor selection rather than by truncating imputed values afterward. After the initial analyses, quality assessment identified that 40.3% of imputed pack-year values among ever smokers fell outside recipient-specific ranges. Multiple imputation was therefore repeated using the constrained donor-selection procedure, with the other imputation specifications retained. No violations of these bounds were identified in the revised data sets. Across the 9 primary associations, estimated percentage differences decreased by 0.02 to 0.35 percentage points, and the same 5 associations met the false discovery rate (FDR) threshold.

Imputation diagnostics included assessment of chain convergence, observed and imputed distributions, and consistency with questionnaire-derived constraints. Where calculable, R-hat values ranged from 0.99 to 1.07 for analysis covariates and were 1.13 for the auxiliary family income variable. The prespecified 30 iterations were retained. Observed values were unchanged, and all 50 imputed data sets contained 1,954 participants. Some uncertainty remained in imputed pack-years when questionnaire information was insufficient to define informative upper bounds.

Regression estimates were pooled using Rubin's rules with the Barnard-Rubin adjustment, specifying the survey design degrees of freedom (29) as the complete-data degrees of freedom. The primary choice was made before examining association estimates. Sensitivity analyses used the default survey residual degrees of freedom, which were 5 for model 3.

#### 5. Additional and Sensitivity Analyses

##### *Between-Biomarker Comparisons*

Each log-transformed cardiac biomarker was standardized using its weighted mean and SD in the final analytic sample ($N = 1,954$), applying WTDN4YR. Standardization parameters were held constant across the 50 imputed data sets. For each primary aging measure, 2 within-person differences were calculated: standardized log NT-proBNP minus standardized log hs-cTnT and standardized log NT-proBNP minus standardized log hs-cTnI (Abbott). Each difference was regressed on the aging measure using model 3 covariates and the primary survey design. This approach incorporates the covariance between biomarker-specific regression estimates. The equivalence of the contrast coefficient to the difference between separately estimated standardized coefficients was verified within each imputed data set. Contrast estimates were pooled using the same multiple imputation inference procedure as the primary analysis. The 6 contrasts constituted a separate Benjamini-Hochberg FDR testing family.

Between-biomarker comparisons were included in the original analysis plan, but the final standardization procedure, contrast specifications, and separate FDR testing family were determined after examination of the primary associations and before estimation of the contrasts.

##### *Sensitivity and Additional Analyses*

Biological and clinical sensitivity analyses included additional adjustment for DNA methylation–estimated leukocyte proportions or log-transformed C-reactive protein, restriction to participants with eGFR of 60 mL/min/1.73 $m^2$ or greater, and restriction to never smokers. Estimated leukocyte proportions included CD8+ and CD4+ T cells, natural killer cells, B cells, and monocytes, with neutrophils omitted. Smoking status and pack-years were omitted from models restricted to never smokers. Methodological sensitivity analyses included complete-case analysis, alternative surplus-serum biomarker weights (WTSSCB4Y), unweighted regression, omission of pack-years, additional adjustment for lipid-lowering medication, exclusion of participants with top-coded age, and alternative inference degrees of freedom. Two analyses assessed the handling of low biomarker concentrations. First, all concentrations classified as below the LoD were replaced with the assay-specific LoD divided by the square root of 2. Second, survey-weighted left-censored normal regression was performed on the log scale, using the logarithm of the LoD as the censoring threshold. Estimates from the latter models represent percentage differences in the geometric mean of the latent biomarker distribution. Additional aging measures and alternative hs-cTnI assays were evaluated using model 3 and the final imputed data sets. The DNAmTL analysis was added post hoc, after the other analysis results were known, and was considered exploratory. No multiplicity adjustment was applied to these additional or sensitivity analyses.

Two initially planned supplementary analyses, inverse probability weighting for biomarker availability and analyses using clinical biomarker thresholds, were subsequently omitted after review of the primary results. Neither analysis was performed.

#### II. eMethods Tables

Table 1. Variable definitions and derivation

| Variable | Definition | Role |
| --- | --- | --- |
| GrimAge2 acceleration | Residual of GrimAge2 on chronological age from survey-weighted (WTDN4YR) regression in the DNA methylation reference sample (N = 2,532), standardized to a weighted z score (constants fixed in the reference sample) | Exposure (primary) |
| PhenoAge acceleration | Residual of PhenoAge on chronological age (same method), weighted z score | Exposure (primary) |
| DunedinPoAm | Weighted z score of the raw DunedinPoAm value (years of biological aging per chronological year); age adjusted in the models | Exposure (primary) |
| Additional clocks (Horvath, Hannum, Skin & Blood, GrimAge version 1) | Residual of each clock on age in the reference sample, weighted z score | Exposure (supplementary) |
| DNAm telomere length (exploratory) | HorvathTelo (DNAmTL) residual on age in the reference sample, weighted z score; original direction (higher = longer estimated telomere length) | Exposure (exploratory) |
| NT-proBNP | Natural log of surplus-serum NT-proBNP (pg/mL); CDC values retained, including the below-LoD substitute (3.54 pg/mL) | Outcome |
| hs-cTnT | Natural log of hs-cTnT (ng/L); raw values of 0 set to $3/\sqrt{2}$; CDC-imputed values retained; measured values below LoD retained | Outcome |
| hs-cTnI (Abbott) | Natural log of hs-cTnI, Abbott assay (ng/L); raw values of 0 set to $1.7/\sqrt{2}$; measured values below LoD retained | Outcome (primary troponin I) |
| hs-cTnI (Siemens, Ortho) | Natural log of hs-cTnI (ng/L); raw values of 0 set to $\text{LoD}/\sqrt{2}$ (Siemens 1.6, Ortho 0.39 ng/L); analyzed among participants with an available value | Outcome (supplementary) |
| Age | RIDAGEYR (85 = 85 years or older, top-coded); age squared centered at the weighted mean age of the reference sample | Model 1 covariate |
| Sex | RIAGENDR | Model 1 covariate |
| Race and ethnicity | RIDRETH1, 5 categories (reference, non-Hispanic White) | Model 1 covariate |
| Survey cycle | SDDSRVYR (reference, 1999–2000) | Model 1 covariate |
| Education | DMDEDUC2: less than high school, high school or GED, more than high school (reference, less than high school; treatment coding) | Model 2 covariate |
| Family income-to-poverty ratio | INDFMPIR (continuous; 5 = 5 or higher) | Model 2 covariate |
| Smoking status | Never (SMQ020 = 2), former (SMQ020 = 1 and SMQ040 = 3), current (SMQ040 = 1 or 2) | Model 2 covariate |
| Pack-years | Questionnaire based: never smokers 0; former (SMD055 − SMD030) × SMD057/20; current daily (age − SMD030) × SMD070/20; current some days (age − SMD030) × (SMD090 × SMD080/30)/20; missing if a required item was missing, SMD030 = 0, or the value was negative | Model 2 covariate |
| Alcohol use | Any alcohol in the past 12 months (ALQ120Q > 0); no if ALQ120Q = 0 or fewer than 12 drinks in lifetime (ALQ110 = 2) | Model 2 covariate |
| Body mass index | BMXBMI | Model 2 covariate |

| | | |
| --- | --- | --- |
| Leisure-time physical activity | Moderate or vigorous leisure-time activity in the past 30 days (PAD200 or PAD320 = 1) | Model 2 covariate |
| Systolic blood pressure | Mean of valid readings BPXSY1–4 | Model 3 covariate |
| Antihypertensive medication | Currently taking prescribed antihypertensive medication (BPQ050A = 1); no if BPQ050A = 2, BPQ020 = 2, or BPQ040A = 2 | Model 3 covariate |
| Diabetes | Yes: physician diagnosis (DIQ010 = 1), insulin (DIQ050 = 1), oral hypoglycemic agent (DIQ070 = 1), or HbA1c ≥6.5%; no: DIQ010 = 2 or 3, no insulin, and HbA1c <6.5%; otherwise missing (for 1999–2000, missing DIQ050 with DIQ010 = 2 or 3 treated as no insulin) | Model 3 covariate |
| Total cholesterol | LBXTC (mg/dL) | Model 3 covariate |
| HDL cholesterol | LBDHDL (mg/dL) | Model 3 covariate |
| eGFR | CKD-EPI 2021 creatinine equation without race; creatinine 1999–2000 calibrated as 1.013 × LBXSCR + 0.147, 2001–2002 LBDSCR as released | Model 3 covariate |
| Cardiovascular disease history (exclusion) | MCQ160B–F (congestive heart failure, coronary heart disease, angina, heart attack, stroke): all no = included; any yes or unknown = excluded | Eligibility |
| Lipid-lowering medication | Prescription medication file (RXD240B): statin, fibrate, niacin, ezetimibe, or bile acid sequestrant; none reported (RXD030 = 2) = no; unknown drug names = missing; not imputed | Sensitivity covariate |
| Leukocyte composition | DNA methylation-estimated proportions of CD8+ T cells, CD4+ T cells, natural killer cells, B cells, and monocytes (neutrophils omitted as the reference) | Sensitivity covariate |
| C-reactive protein | Natural log of serum CRP (LBXCRP, mg/dL) | Sensitivity covariate |

Abbreviations: CDC, Centers for Disease Control and Prevention; CKD-EPI, Chronic Kidney Disease Epidemiology Collaboration; CRP, C-reactive protein; DNAm, DNA methylation; eGFR, estimated glomerular filtration rate; GED, General Educational Development; HDL, high-density lipoprotein; hs-cTnI, high-sensitivity cardiac troponin I; hs-cTnT, high-sensitivity cardiac troponin T; LoD, limit of detection; NT-proBNP, N-terminal pro–B-type natriuretic peptide.

Table 2. Multiple imputation methods and diagnostics

A. Missing data, imputation methods, and convergence (N = 1,954)

| Variable | Missing, No. (%) | Imputation method | R-hat |
| --- | --- | --- | --- |
| Education | 4 (0.20) | Proportional-odds regression | 0.99 |
| Income-to-poverty ratio | 226 (11.57) | Predictive mean matching | 1.06 |
| Smoking status | 5 (0.26) | Multinomial regression | 1.07 |
| Pack-years | 119 (6.09) | Recipient-restricted PMM; structural 0 for never smokers | 1.02 |
| Alcohol use | 91 (4.66) | Logistic regression | 1.00 |
| Body mass index | 67 (3.43) | Predictive mean matching | 1.00 |
| Leisure-time physical activity | 2 (0.10) | Logistic regression | — |
| Systolic blood pressure | 75 (3.84) | Predictive mean matching | 0.99 |
| Antihypertensive medication | 13 (0.67) | Logistic regression | 1.01 |
| Diabetes | 2 (0.10) | Logistic regression | — |
| HDL cholesterol | 1 (0.05) | Predictive mean matching | — |
| eGFR | 1 (0.05) | Predictive mean matching | — |
| Family income <$20,000 | 93 (4.76) | Logistic regression | 1.13 |

Abbreviation: PMM, predictive mean matching. Missing counts and percentages are unweighted. R-hat was calculated from chain means over the final 15 iterations; dashes indicate variables with 2 or fewer missing values, for which R-hat was not calculated. The auxiliary family income variable was used only in the income-to-poverty ratio imputation model. Fifty imputations and 30 iterations were used; no missing values remained after imputation.

B. Observed and imputed values

| Variable | Summary | Observed | Imputed |
| --- | --- | --- | --- |
| Income-to-poverty ratio | Mean (SD) | 2.65 (1.60) | 2.44 (1.57) |
| Pack-years | Mean (SD) | 13.82 (23.99) | 13.49 (20.96) |
| Body mass index | Mean (SD) | 28.48 (5.80) | 28.20 (6.15) |
| Systolic blood pressure | Mean (SD) | 137.11 (21.83) | 136.88 (21.42) |
| HDL cholesterol | Mean (SD) | 53.04 (16.27) | 53.10 (12.45) |
| eGFR | Mean (SD) | 82.70 (18.57) | 85.19 (12.99) |
| Education | %, less than high school | 44.4 | 67.5 |
| Education | %, high school or GED | 20.7 | 11.5 |
| Education | %, more than high school | 35.0 | 21.0 |
| Smoking status | %, Never | 47.3 | 42.4 |
| Smoking status | %, Former | 36.7 | 47.6 |
| Smoking status | %, Current | 16.0 | 10.0 |
| Alcohol use | %, No | 43.5 | 53.3 |
| Alcohol use | %, Yes | 56.5 | 46.7 |
| Leisure-time physical activity | %, No | 54.3 | 59.0 |
| Leisure-time physical activity | %, Yes | 45.7 | 41.0 |

| | | | |
| --- | --- | --- | --- |
| Antihypertensive medication | %, No | 65.9 | 69.5 |
| Antihypertensive medication | %, Yes | 34.1 | 30.5 |
| Diabetes | %, No | 80.5 | 47.0 |
| Diabetes | %, Yes | 19.5 | 53.0 |
| Family income <$20,000 (auxiliary) | %, <20k | 36.3 | 55.0 |
| Family income <$20,000 (auxiliary) | %, >=20k | 63.7 | 45.0 |

Observed: participants with observed values. Imputed: imputed values pooled across 50 data sets. All summaries are unweighted. Differences between observed and imputed distributions can occur under missing at random.

Abbreviations: eGFR, estimated glomerular filtration rate; GED, General Educational Development; HDL, high-density lipoprotein.

Table 3. Analytical characteristics of the 3 high-sensitivity cardiac troponin I assays

| Characteristic | Abbott (primary) | Siemens | Ortho |
| --- | --- | --- | --- |
| No. analyzed | 1,954 | 1,908 | 1,945 |
| Missing, No. | 0 | 46 | 9 |
| LoB, ng/L | 0.9 | 0.5 | 0.14 |
| LoD, ng/L | 1.7 | 1.6 | 0.39 |
| LoQ, ng/L | 2.3 | 2.5 | 1.23 |
| Below LoD, No. (unweighted %; weighted % [SE]) | 481 (24.6; 27.8 [1.5]) | 244 (12.8; 15.2 [1.4]) | 473 (24.3; 27.2 [1.9]) |
| Below LoQ, No. (unweighted %; weighted % [SE]) | 814 (41.7; 45.4 [2.0]) | 519 (27.2; 31.3 [2.0]) | 1,217 (62.6; 66.3 [1.7]) |
| Below LoQ: original zero, No. | 4 | 23 | 122 |
| Below LoQ: CDC-substituted, No. | 0 | 4 | 0 |
| Below LoQ: measured positive < LoD, No. | 477 | 221 | 351 |
| Below LoQ: measured ≥ LoD and < LoQ, No. | 333 | 271 | 744 |

Assay-specific thresholds are from CDC NHANES SSTROP_A documentation. Percentages use the assay-specific analytic sample; weighted percentages and design-based SEs use WTDN4YR. Counts below LoQ include original zero values, CDC-substituted values and positive measured values strictly below the LoQ, without double counting. Values equal to LoQ are excluded. The four Siemens CDC-substituted values ($2.5/\sqrt{2}$ ng/L) are below LoQ but not classified below LoD on the basis of the released value.

Abbreviations: LoB, limit of blank; LoD, limit of detection; LoQ, limit of quantitation; SE, standard error; hs-cTnI, high-sensitivity cardiac troponin I.

### III. eTables and eFigure

eTable 1. Missing data and correlations among primary epigenetic aging measures

A. Missing data before multiple imputation (N = 1,954)

| Variable | Role | Models | Missing, No. (%) |
| --- | --- | --- | ---: |
| Epigenetic aging measures<br>(GrimAge2, PhenoAge, DunedinPoAm) | Exposure | All | 0 (0) |
| Cardiac biomarkers<br>(NT-proBNP, hs-cTnT, hs-cTnI [Abbott]) | Outcome | All | 0 (0) |
| Age, sex, race and ethnicity, survey cycle | Covariate | M1–M3 | 0 (0) |
| Total cholesterol | Covariate | M3 | 0 (0) |
| Education | Covariate | M2–M3 | 4 (0.2) |
| Income-to-poverty ratio | Covariate | M2–M3 | 226 (11.6) |
| Smoking status | Covariate | M2–M3 | 5 (0.3) |
| Pack-years | Covariate | M2–M3 | 119 (6.1) |
| Alcohol use | Covariate | M2–M3 | 91 (4.7) |
| Body mass index | Covariate | M2–M3 | 67 (3.4) |
| Leisure-time physical activity | Covariate | M2–M3 | 2 (0.1) |
| Systolic blood pressure | Covariate | M3 | 75 (3.8) |
| Antihypertensive medication | Covariate | M3 | 13 (0.7) |
| Diabetes | Covariate | M3 | 2 (0.1) |
| HDL cholesterol | Covariate | M3 | 1 (0.05) |
| eGFR | Covariate | M3 | 1 (0.05) |
| Family income <$20,000 | Auxiliary | Imputation model only | 93 (4.8) |

Missing counts and percentages are unweighted. Imputation methods are described in eMethods Table 2. Correlations above the diagonal are survey-weighted (WTDN4YR), and those below the diagonal are unweighted. All correlations were calculated using 1954 participants.

B. Pearson correlation coefficients

| Aging measure | GrimAge2 acceleration | PhenoAge acceleration | DunedinPoAm |
| --- | --- | ---: | ---: |
| GrimAge2 acceleration | 1 | 0.45 | 0.77 |
| PhenoAge acceleration | 0.46[a] | 1 | 0.36 |
| DunedinPoAm | 0.73[a] | 0.37[a] | 1 |

Missingness is unweighted; the auxiliary variable was used only for imputation. Correlations above the diagonal are weighted (WTDN4YR); those below the diagonal are unweighted. All correlations use 1,954 participants.

eTable 2. Primary and secondary associations of epigenetic aging measures with cardiac biomarkers

| Aging measure | Biomarker | Model | % Difference (95% CI) | P value | FDR q value |
| --- | --- | --- | --- | --- | --- |
| **Primary aging measures (Models 1–3)** | | | | | |
| GrimAge2 acceleration | NT-proBNP | 1 | 12.3 (7.0 to 17.9) | <.001 | — |
| GrimAge2 acceleration | NT-proBNP | 2 | 14.4 (6.3 to 23.2) | <.001 | — |
| GrimAge2 acceleration | NT-proBNP | 3 | 13.9 (6.0 to 22.4) | <.001 | .004 |
| GrimAge2 acceleration | hs-cTnT | 1 | 5.3 (2.3 to 8.4) | .001 | — |
| GrimAge2 acceleration | hs-cTnT | 2 | 6.0 (1.7 to 10.5) | .007 | — |
| GrimAge2 acceleration | hs-cTnT | 3 | 4.9 (0.7 to 9.3) | .02 | .04 |
| GrimAge2 acceleration | hs-cTnI | 1 | 6.8 (2.1 to 11.7) | .006 | — |
| GrimAge2 acceleration | hs-cTnI | 2 | 6.5 (0.6 to 12.8) | .03 | — |
| GrimAge2 acceleration | hs-cTnI | 3 | 5.3 (−0.1 to 11.1) | .054 | .08 |
| PhenoAge acceleration | NT-proBNP | 1 | 14.6 (9.3 to 20.3) | <.001 | — |
| PhenoAge acceleration | NT-proBNP | 2 | 14.4 (8.4 to 20.7) | <.001 | — |
| PhenoAge acceleration | NT-proBNP | 3 | 12.0 (6.0 to 18.2) | <.001 | .002 |
| PhenoAge acceleration | hs-cTnT | 1 | 3.0 (0.1 to 5.9) | .04 | — |
| PhenoAge acceleration | hs-cTnT | 2 | 2.1 (−0.7 to 5.0) | .13 | — |
| PhenoAge acceleration | hs-cTnT | 3 | 1.5 (−1.0 to 4.1) | .23 | .24 |
| PhenoAge acceleration | hs-cTnI | 1 | 4.4 (0.01 to 8.9) | .0497 | — |
| PhenoAge acceleration | hs-cTnI | 2 | 2.8 (−1.4 to 7.2) | .19 | — |
| PhenoAge acceleration | hs-cTnI | 3 | 2.1 (−1.5 to 5.8) | .24 | .24 |
| DunedinPoAm | NT-proBNP | 1 | 11.3 (5.9 to 17.0) | <.001 | — |
| DunedinPoAm | NT-proBNP | 2 | 11.8 (5.2 to 18.9) | <.001 | — |
| DunedinPoAm | NT-proBNP | 3 | 9.5 (3.4 to 15.9) | .003 | .010 |
| DunedinPoAm | hs-cTnT | 1 | 4.3 (0.9 to 7.9) | .02 | — |
| DunedinPoAm | hs-cTnT | 2 | 4.0 (0.4 to 7.7) | .03 | — |
| DunedinPoAm | hs-cTnT | 3 | 3.4 (−0.2 to 7.1) | .07 | .08 |
| DunedinPoAm | hs-cTnI | 1 | 7.1 (3.4 to 10.9) | <.001 | — |
| DunedinPoAm | hs-cTnI | 2 | 6.4 (2.4 to 10.5) | .003 | — |
| DunedinPoAm | hs-cTnI | 3 | 5.1 (1.2 to 9.2) | .01 | .03 |
| **Additional epigenetic clocks (Model 3)** | | | | | |
| Horvath acceleration | NT-proBNP | 3 | 1.4 (−4.3 to 7.3) | .63 | — |
| Horvath acceleration | hs-cTnT | 3 | 1.1 (−1.5 to 3.8) | .40 | — |
| Horvath acceleration | hs-cTnI | 3 | 0.5 (−2.8 to 3.9) | .76 | — |
| Hannum acceleration | NT-proBNP | 3 | 5.3 (−1.4 to 12.6) | .12 | — |
| Hannum acceleration | hs-cTnT | 3 | 2.2 (−1.4 to 5.9) | .23 | — |
| Hannum acceleration | hs-cTnI | 3 | 0.8 (−3.4 to 5.2) | .70 | — |
| Skin & Blood acceleration | NT-proBNP | 3 | 3.5 (−1.9 to 9.2) | .20 | — |
| Skin & Blood acceleration | hs-cTnT | 3 | −0.01 (−3.0 to 3.1) | >.99 | — |
| Skin & Blood acceleration | hs-cTnI | 3 | −0.5 (−4.3 to 3.5) | .79 | — |
| GrimAge acceleration | NT-proBNP | 3 | 12.9 (4.8 to 21.6) | .003 | — |
| GrimAge acceleration | hs-cTnT | 3 | 5.2 (0.8 to 9.7) | .02 | — |
| GrimAge acceleration | hs-cTnI | 3 | 4.4 (−1.7 to 10.8) | .16 | — |
| **Exploratory supplementary analysis (Model 3)** | | | | | |
| DNAmTL | NT-proBNP | 3 | −5.3 (−9.9 to −0.4) | .03 | — |
| DNAmTL | hs-cTnT | 3 | −1.5 (−4.7 to 1.9) | .38 | — |
| DNAmTL | hs-cTnI | 3 | −5.0 (−8.1 to −1.7) | .004 | — |

Estimates are percentage differences in concentration per 1-SD higher aging measure, with 95% CIs, from regression of natural log–transformed concentrations. Survey-weighted estimates (WTDN4YR) were pooled across 50 imputed data sets using Rubin’s rules with Barnard–Rubin degrees of freedom (complete-data df, 29). N = 1,954. Model 1 adjusted for age, age squared, sex, race and ethnicity, and survey cycle. Model 2 additionally adjusted for education, family income-to-poverty ratio, smoking status, pack-years, alcohol use, BMI, and leisure-time physical activity. Model 3 additionally adjusted for systolic blood pressure, antihypertensive medication, diabetes, total and HDL cholesterol, and eGFR. FDR adjustment (Benjamini–Hochberg) was limited to the 9 primary Model 3 associations. Additional aging measures were analyzed in Model 3 only, without FDR adjustment. DNAmTL is an exploratory analysis specified after the other results were known but before its own results were generated; higher age-residualized, standardized DNAmTL indicates longer estimated telomere length relative to age.

Abbreviations: eGFR, estimated glomerular filtration rate; FDR, false discovery rate; HDL, high-density lipoprotein; hs-cTnI, high-sensitivity cardiac troponin I; hs-cTnT, high-sensitivity cardiac troponin T; NT-proBNP, N-terminal pro–B-type natriuretic peptide. DNAmTL, DNA methylation–estimated telomere length.

eTable 3. Sensitivity analyses for biological and clinical factors

| Analysis | Aging measure | No. | NT-proBNP, % (95% CI) | NT-proBNP, P | hs-cTnT, % (95% CI) | hs-cTnT, P | hs-cTnI (Abbott), % (95% CI) | hs-cTnI, P |
| --- | --- | --- | --- | --- | --- | --- | --- | --- |
| Primary analysis (Model 3) | GrimAge2 acceleration | 1,954 | 13.9 (6.0 to 22.4) | <.001 | 4.9 (0.7 to 9.3) | .02 | 5.3 (−0.1 to 11.1) | .054 |
| | PhenoAge acceleration | 1,954 | 12.0 (6.0 to 18.2) | <.001 | 1.5 (−1.0 to 4.1) | .23 | 2.1 (−1.5 to 5.8) | .24 |
| | DunedinPoAm | 1,954 | 9.5 (3.4 to 15.9) | .003 | 3.4 (−0.2 to 7.1) | .07 | 5.1 (1.2 to 9.2) | .01 |
| Additional adjustment for estimated leukocyte composition | GrimAge2 acceleration | 1,954 | 12.9 (4.6 to 21.9) | .003 | 4.1 (−0.3 to 8.7) | .07 | 5.4 (−1.4 to 12.7) | .12 |
| | PhenoAge acceleration | 1,954 | 11.3 (6.5 to 16.3) | <.001 | 0.5 (−1.8 to 2.8) | .65 | 1.4 (−2.6 to 5.5) | .49 |
| | DunedinPoAm | 1,954 | 8.2 (2.0 to 14.7) | .01 | 2.6 (−1.7 to 7.1) | .24 | 4.7 (−0.3 to 9.9) | .06 |
| Additional adjustment for C-reactive protein (ln CRP) | GrimAge2 acceleration | 1,954 | 10.1 (1.5 to 19.5) | .02 | 4.9 (0.6 to 9.3) | .03 | 3.9 (−2.0 to 10.1) | .19 |
| | PhenoAge acceleration | 1,954 | 10.3 (4.8 to 16.1) | <.001 | 1.4 (−1.2 to 4.1) | .29 | 1.4 (−2.0 to 5.0) | .41 |
| | DunedinPoAm | 1,954 | 6.2 (0.8 to 11.8) | .03 | 3.2 (−0.7 to 7.3) | .11 | 3.9 (−0.4 to 8.4) | .08 |
| Restriction to eGFR ≥60 mL/min/1.73 $m^2$ | GrimAge2 acceleration | 1,728–1,729 | 13.3 (4.3 to 23.0) | .004 | 4.7 (0.3 to 9.3) | .04 | 5.3 (−0.5 to 11.4) | .07 |
| | PhenoAge acceleration | 1,728–1,729 | 10.8 (4.6 to 17.4) | .001 | 1.2 (−1.6 to 4.1) | .38 | 1.5 (−2.4 to 5.6) | .43 |
| | DunedinPoAm | 1,728–1,729 | 9.0 (2.3 to 16.2) | .01 | 3.0 (−0.8 to 7.0) | .12 | 4.4 (0.01 to 9.0) | .049 |
| Restriction to never smokers | GrimAge2 acceleration | 921–925 | 22.1 (11.8 to 33.3) | <.001 | 7.1 (−0.8 to 15.5) | .08 | 14.7 (6.4 to 23.6) | <.001 |
| | PhenoAge acceleration | 921–925 | 11.6 (5.3 to 18.4) | <.001 | 0.9 (−3.0 to 5.0) | .65 | 4.2 (−0.5 to 9.2) | .08 |
| | DunedinPoAm | 921–925 | 11.8 (1.8 to 22.8) | .02 | 4.1 (−0.8 to 9.2) | .10 | 8.2 (1.1 to 15.9) | .03 |

Estimates are percentage differences in concentration per 1-SD higher aging measure, with 95% CIs, from regression of natural log–transformed concentrations. Survey-weighted estimates (WTDN4YR) were pooled across 50 imputed data sets using Rubin’s rules with Barnard–Rubin degrees of freedom (complete-data df, 29). Leukocyte adjustment included estimated CD8+ and CD4+ T cells, natural killer cells, B cells, and monocytes (neutrophils omitted). CRP was log-transformed. Restriction analyses used survey domains and sample-size ranges reflect imputation. Smoking status and pack-years were omitted from models restricted to never smokers. No multiplicity adjustment was applied.

Abbreviations: eGFR, estimated glomerular filtration rate; FDR, false discovery rate; HDL, high-density lipoprotein; hs-cTnI, high-sensitivity cardiac troponin I; hs-cTnT, high-sensitivity cardiac troponin T; NT-proBNP, N-terminal pro–B-type natriuretic peptide. CRP, C-reactive protein.

eTable 4. Robustness across alternative analytical specifications

| Analysis | Aging measure | No. | NT-proBNP,<br>% (95% CI) | NT-proBNP, P | hs-cTnT,<br>% (95% CI) | hs-cTnT, P | hs-cTnI (Abbott),<br>% (95% CI) | hs-cTnI, P |
|---|---|---|---|---|---|---|---|---|
| Primary analysis (Model 3) | GrimAge2 acceleration | 1,954 | 13.9 (6.0 to 22.4) | <.001 | 4.9 (0.7 to 9.3) | .02 | 5.3 (−0.1 to 11.1) | .054 |
| | PhenoAge acceleration | 1,954 | 12.0 (6.0 to 18.2) | <.001 | 1.5 (−1.0 to 4.1) | .23 | 2.1 (−1.5 to 5.8) | .24 |
| | DunedinPoAm | 1,954 | 9.5 (3.4 to 15.9) | .003 | 3.4 (−0.2 to 7.1) | .07 | 5.1 (1.2 to 9.2) | .01 |
| Complete-case analysis<br>(no imputation) | GrimAge2 acceleration | 1,486 | 15.1 (7.0 to 23.7) | <.001 | 5.6 (1.0 to 10.4) | .02 | 4.0 (−2.2 to 10.5) | .20 |
| | PhenoAge acceleration | 1,486 | 9.0 (1.1 to 17.5) | .03 | 1.6 (−1.4 to 4.6) | .28 | 1.1 (−2.5 to 4.8) | .56 |
| | DunedinPoAm | 1,486 | 11.9 (4.3 to 20.0) | .003 | 3.7 (−0.6 to 8.2) | .09 | 4.9 (0.9 to 9.1) | .02 |
| Alternative weight (WTSSCB4Y) | GrimAge2 acceleration | 1,954 | 14.7 (7.5 to 22.4) | <.001 | 5.5 (1.1 to 10.2) | .02 | 5.0 (0.02 to 10.2) | .049 |
| | PhenoAge acceleration | 1,954 | 11.7 (6.1 to 17.6) | <.001 | 2.0 (−0.5 to 4.6) | .11 | 2.6 (−0.7 to 6.1) | .12 |
| | DunedinPoAm | 1,954 | 9.8 (4.6 to 15.3) | <.001 | 4.0 (−0.3 to 8.4) | .06 | 5.2 (1.5 to 9.0) | .007 |
| Unweighted analysis | GrimAge2 acceleration | 1,954 | 18.7 (12.1 to 25.6) | <.001 | 6.6 (3.7 to 9.6) | <.001 | 5.9 (1.6 to 10.4) | .007 |
| | PhenoAge acceleration | 1,954 | 11.4 (6.8 to 16.2) | <.001 | 3.3 (1.2 to 5.4) | .002 | 3.9 (0.8 to 7.2) | .01 |
| | DunedinPoAm | 1,954 | 10.9 (5.1 to 17.0) | <.001 | 3.5 (0.9 to 6.2) | .009 | 4.2 (0.2 to 8.4) | .04 |
| Below-LoD values set to LoD/√2 | GrimAge2 acceleration | 1,954 | 13.9 (6.0 to 22.4) | <.001 | 4.9 (1.0 to 8.9) | .01 | 4.9 (−0.3 to 10.4) | .06 |
| | PhenoAge acceleration | 1,954 | 12.0 (6.0 to 18.2) | <.001 | 1.9 (−0.5 to 4.3) | .12 | 2.5 (−0.8 to 5.9) | .14 |
| | DunedinPoAm | 1,954 | 9.5 (3.4 to 15.9) | .003 | 3.1 (−0.7 to 7.0) | .11 | 4.6 (0.7 to 8.7) | .02 |
| Left-censored (Tobit) regression | GrimAge2 acceleration | 1,954 | 13.9 (6.0 to 22.4) | <.001 | 5.0 (1.3 to 8.9) | .010 | 5.9 (−0.1 to 12.2) | .053 |
| | PhenoAge acceleration | 1,954 | 12.0 (6.0 to 18.2) | <.001 | 1.8 (−0.5 to 4.2) | .12 | 2.9 (−1.1 to 7.0) | .15 |
| | DunedinPoAm | 1,954 | 9.5 (3.4 to 15.9) | .003 | 3.2 (−0.5 to 7.1) | .09 | 5.4 (0.9 to 10.0) | .02 |
| Default survey residual df | GrimAge2 acceleration | 1,954 | 13.9 (3.1 to 25.9) | .02 | 4.9 (−0.9 to 11.1) | .08 | 5.3 (−2.2 to 13.4) | .12 |
| | PhenoAge acceleration | 1,954 | 12.0 (3.8 to 20.8) | .02 | 1.5 (−2.0 to 5.2) | .29 | 2.1 (−2.8 to 7.3) | .30 |
| | DunedinPoAm | 1,954 | 9.5 (1.1 to 18.5) | .04 | 3.4 (−1.6 to 8.6) | .13 | 5.1 (−0.3 to 10.8) | .06 |
| Model 3 without pack-years | GrimAge2 acceleration | 1,954 | 14.0 (6.3 to 22.1) | <.001 | 4.9 (0.8 to 9.3) | .02 | 4.3 (−1.2 to 10.0) | .12 |
| | PhenoAge acceleration | 1,954 | 12.1 (6.1 to 18.4) | <.001 | 1.6 (−1.0 to 4.2) | .22 | 2.0 (−1.6 to 5.7) | .27 |
| | DunedinPoAm | 1,954 | 9.7 (3.2 to 16.6) | .004 | 3.5 (−0.2 to 7.2) | .06 | 4.3 (0.3 to 8.4) | .04 |
| Additional adjustment for lipid-lowering medication | GrimAge2 acceleration | 1,923 | 14.1 (5.5 to 23.3) | .002 | 5.0 (0.4 to 9.7) | .03 | 5.3 (−0.3 to 11.2) | .06 |
| | PhenoAge acceleration | 1,923 | 11.6 (5.8 to 17.6) | <.001 | 1.3 (−1.2 to 3.9) | .30 | 2.1 (−1.4 to 5.7) | .23 |

| | | | | | | | | |
|---|---|---|---|---|---|---|---|---|
| | DunedinPoAm | 1,923 | 9.8 (3.2 to 16.9) | .004 | 3.4 (−0.3 to 7.3) | .07 | 5.0 (1.1 to 9.1) | .01 |
| Exclusion of top-coded age (85 y), re-standardized in ages 50–84 y | GrimAge2 acceleration | 1,868 | 14.4 (6.1 to 23.4) | .001 | 4.7 (0.3 to 9.2) | .04 | 4.7 (−1.0 to 10.8) | .10 |
| | PhenoAge acceleration | 1,868 | 11.4 (5.3 to 17.8) | <.001 | 1.2 (−1.5 to 3.9) | .39 | 1.3 (−2.4 to 5.1) | .50 |
| | DunedinPoAm | 1,868 | 10.1 (4.0 to 16.6) | .002 | 3.3 (−0.3 to 7.0) | .07 | 4.7 (0.7 to 8.8) | .02 |

Complete-case analysis included participants with complete model 3 data (n = 1486), without imputation, using 29 survey design degrees of freedom.

Alternative weight: NHANES surplus-specimen cardiac biomarker weight (WTSSCB4Y; design built on the 2,481 reference participants with this weight). Unweighted: ordinary least squares without survey weights, pooled with complete-data df = $n - p$. Below-LoD values set to $LoD/\sqrt{2}$: all values below the limit of detection (including measured positive values) replaced by $LoD/\sqrt{2}$. Left-censored regression: normal Tobit model on the log scale with censoring at ln(LoD) (svysurvreg). Default survey residual df: Barnard-Rubin pooling with the svyglm residual df (Model 3: 5) instead of the design df. Model 3 without pack-years: pack-years omitted from Model 3. Additional adjustment for lipid-lowering medication: Model 3 plus current prescription lipid-lowering medication (statins, fibrates, niacin, ezetimibe, or bile acid sequestrants; NHANES prescription medication questionnaire), domain analysis among participants with nonmissing medication data (N = 1,923; not imputed). Exclusion of age 85 years: participants with top-coded age (≥85 y) excluded and aging measures re-standardized in the 50- to 84-year reference sample. All estimates are for Model 3. Effects are percentage differences per 1-SD higher aging measure; Tobit estimates refer to the latent biomarker distribution. Sensitivity analyses were not adjusted for multiple comparisons.

Abbreviations: eGFR, estimated glomerular filtration rate; FDR, false discovery rate; HDL, high-density lipoprotein; hs-cTnI, high-sensitivity cardiac troponin I; hs-cTnT, high-sensitivity cardiac troponin T; NT-proBNP, N-terminal pro–B-type natriuretic peptide. LoD, limit of detection.

eFigure 1. Flow of participants through the study

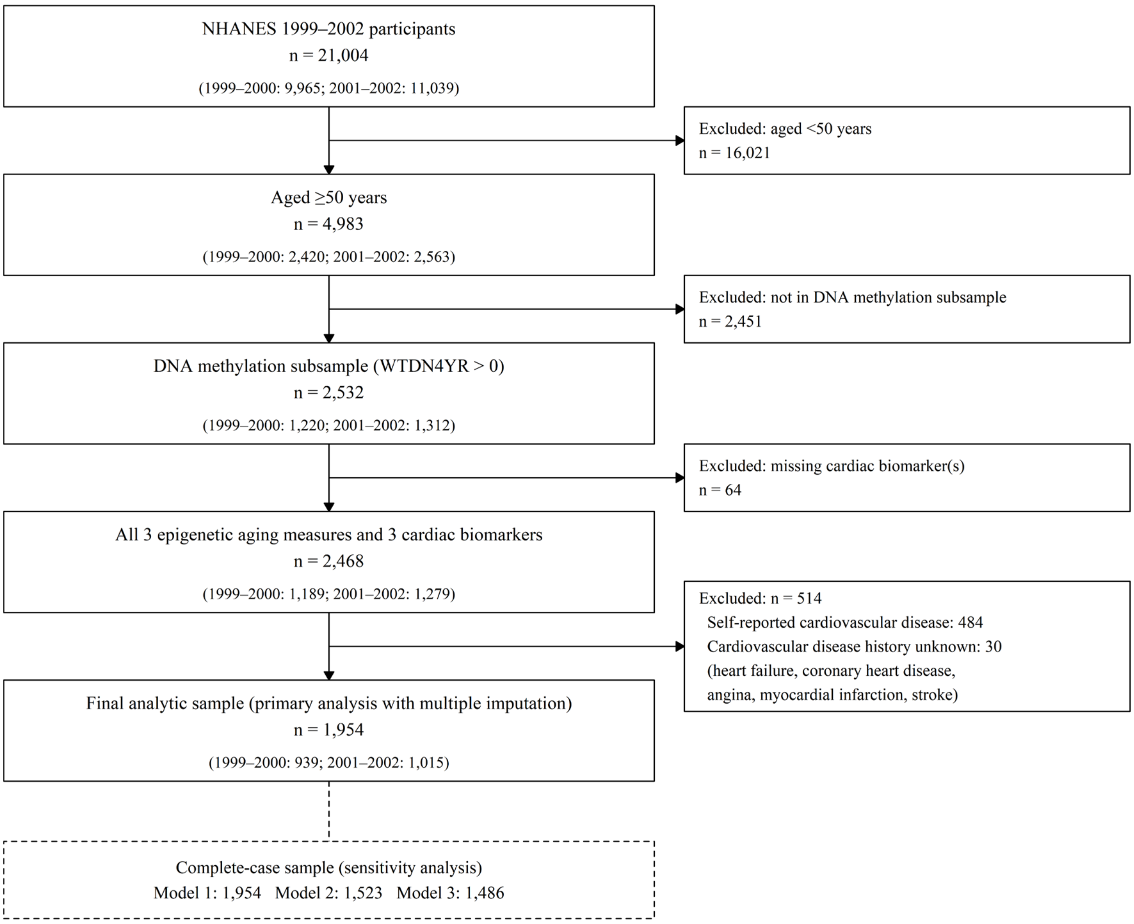


Numbers are unweighted. The reference sample comprised participants aged 50 years or older with positive DNA methylation subsample weights (N = 2,532). Participants with self-reported physician-diagnosed heart failure, coronary heart disease, angina, myocardial infarction, or stroke, or unknown cardiovascular disease history, were excluded. Missing covariates were multiply imputed for the primary analysis (N = 1,954). Complete-case samples were used in sensitivity analyses.
